# Early-Pregnancy Metal Mixtures and Maternal DNA Methylation-Based Aging in Late Pregnancy

**DOI:** 10.64898/2026.12.07.26369703

**Authors:** Luis E. Maldonado, Sahra Mohazzab-Hosseinian, Max T. Aung, Sandrah P. Eckel, Shohreh F. Farzan, Theresa M. Bastain, Caitlin G. Howe, John D. Meeker, Tingyu Yang, Jill E. Johnston, Rima Habre, Helen B. Foley, Carrie V. Breton

**Affiliations:** Division of Environmental Health, Department of Population and Public Health Sciences, Keck School of Medicine, University of Southern California, Los Angeles, CA, USA; Department of Epidemiology, University of Washington, Seattle, Washington, USA; Division of Biostatistics, Department of Population and Public Health Sciences, Keck School of Medicine, University of Southern California, Los Angeles, CA, USA; Bursky School of Public Health, Washington University, St. Louis, MO, USA; Department of Epidemiology, Geisel School of Medicine at Dartmouth, Lebanon, NH, USA; Department of Environmental Health Sciences, School of Public Health, University of Michigan, Ann Arbor, MI, USA; Department of Environmental and Occupational Health, University of California, Irvine, Irvine, CA, USA

**Keywords:** pregnancy, metal mixtures, machine learning, DNA methylation, epigenetic aging, MADRES

## Abstract

**Background:** Pregnancy may alter susceptibility to metals and biological aging. We examined early-pregnancy urinary metal mixtures and maternal DNA methylation (DNAm)-based aging in late pregnancy.

**Methods:** Among 131 MADRES participants, 13 urinary metals were grouped as essential (Co, Cu, Mo, Zn) or nonessential (Sb, Ba, Cs, Ni, Sn, Tl, As, Cd, Hg). Late-pregnancy blood DNAm was used to derive DunedinPACE (primary outcome) and GrimAge2 and Hannum epigenetic age acceleration (EAA; secondary outcomes). Covariate-adjusted hierarchical Bayesian kernel machine regression estimated mixture and metal-specific associations and explored interactions.

**Results:** Jointly setting all 13 metals at the 70th versus 50th percentile was associated with faster DunedinPACE (0.21 SD; 95% credible interval [CrI]: 0.02, 0.39). The corresponding essential-metal contrast was associated with lower Hannum EAA (−0.12 SD; 95% CrI: −0.24, −0.01). Zinc contributed most to the essential-metal association; an interquartile-range increase in Zn was associated with 0.28–0.31 SD lower Hannum EAA across background mixture levels. GrimAge2 EAA showed little evidence of an overall mixture association. No clear interactions were identified.

**Conclusion:** Higher joint metal concentrations were associated with faster DunedinPACE, whereas the essential-metal mixture was inversely associated with Hannum EAA. Associations may differ across DNAm-based aging measures.

## 1. Introduction

Pregnancy is a unique period of rapid physiologic adaptation, during which dramatic endocrine, metabolic, and immune changes can heighten maternal vulnerability to environmental exposures and molecular stress (Varshavsky et al. 2020). These physiologic changes may intersect with molecular processes linked to biological aging, including cellular senescence (Horvath and Raj 2018). DNA methylation (DNAm)-based measures of biological aging are increasingly used to quantify these molecular shifts based on methylation patterns at age-related CpG sites that are not captured by chronological age alone. Studies in pregnancy with repeated DNAm-based aging measures have reported increases in epigenetic age and pace-of-aging estimates over gestation for several clocks (Panelli et al. 2025; Pham et al. 2024; Ryan et al. 2024). These measures include DunedinPACE, which estimates the pace of biological aging; GrimAge/GrimAge2, which estimate mortality- and morbidity-associated epigenetic age; Hannum, which estimates chronological age from blood DNA methylation patterns; and others. Maternal epigenetic aging has been associated with pregnancy outcomes, including preterm birth and preeclampsia, while epigenetic aging more broadly has been linked to inflammation, neurodegeneration, and cardiovascular disease (CVD); associations vary across clocks and study populations (Bozack et al. 2024; Chen et al. 2025; Fan et al. 2024; Gascoigne et al. 2024; Pruszkowska-Przybylska et al. 2022).

Environmental metals are plausible contributors to these molecular aging signatures because metals can induce oxidative stress and inflammation by increasing reactive oxygen species (ROS) production and disrupting redox balance, thereby contributing to DNA damage, lipid peroxidation, and protein alterations (Jomova and Valko 2011). Metals can be broadly classified as essential or nonessential, with essential trace metals required in small amounts for normal biological function (Zoroddu et al. 2019). This distinction is particularly important during pregnancy, when requirements for some essential metals (e.g., Zn, Cu) increase substantially to support increased blood volume for fetal development and placental growth (Grzeszczak et al. 2020). By contrast, nonessential metals serve no known biological role, and many are highly toxic, with prenatal exposures linked to adverse maternal and fetal outcomes, including preeclampsia, preterm birth, and impaired fetal growth (Dettwiler et al. 2023). However, essential and nonessential metals co-occur in nature and may interact in ways that impact health, further complicating our understanding of biological age mechanisms and highlighting the importance of mixture-based approaches that account for multiple co-exposures (Yim et al. 2022).

The most directly comparable metal-mixture studies were conducted outside pregnancy. In 2,301 adults from the Strong Heart Study, a urinary mixture of nonessential metals (W, As, and Cd) was associated with greater GrimAge acceleration and faster DunedinPACE, whereas a mixture of essential metals (Se, Zn, and Mo) was associated with lower DunedinPACE (slower aging) and lower GrimAge age acceleration (younger-than-expected epigenetic age); no metal–metal interactions were identified (Boyer et al. 2023). In a separate study of 22 blood metals in older adults, mixture associations were nonlinear and the metals contributing most strongly to the associations differed across aging measures, including signals for Zn and As (Xiao et al. 2021). More recently, an NHANES analysis reported that a urinary heavy-metal mixture was associated with greater GrimAge-, GrimAge2-, and DunedinPoAm-based aging (DunedinPoAm is the predecessor to DunedinPACE), with Cd, Pb, and W receiving the greatest weights for different aging measures (Wang et al. 2025). In a prospective German cohort of 2,754 mother–infant pairs, late-pregnancy blood concentrations of Mn and Co were positively associated with birth weight, whereas Cd and Cs were inversely associated; BKMR analyses suggested that higher Mn attenuated the inverse associations of Cd and Cs with birth weight (Xiang et al. 2026). Collectively, these studies support associations between environmental metals and biological aging but do not establish a consistent essential-versus-nonessential pattern across populations, exposure assessment matrices, or epigenetic clocks (Boyer et al. 2023; Fadadu et al. 2025; Wang et al. 2025; Xiao et al. 2021).

Although some studies report increases in DNAm-based aging measures across pregnancy (Pham et al. 2024), little is known about associations between metal mixtures and maternal DNAm-based aging during pregnancy. Existing pregnancy-specific research on metals has largely focused on epigenetic gestational age or epigenetic aging in the placenta, cord blood, or offspring (Bozack et al. 2024; Colicino et al. 2024; Huff et al. 2025), leaving maternal epigenetic aging largely unexamined. Among essential metals, higher prenatal Cu, Mn, and Zn have generally been associated with lower epigenetic age acceleration at birth or decelerated placental epigenetic gestational age (Bozack et al. 2024; Huff et al. 2025). In contrast, findings for nonessential metals have been more heterogeneous, although arsenic has been associated with greater epigenetic age acceleration (Colicino et al. 2024; Huff et al. 2025). To our knowledge, no study has evaluated metal exposures as environmental determinants of maternal epigenetic aging in socioeconomically disadvantaged and racially/ethnically diverse populations, despite documented racial/ethnic and socioeconomic disparities in metal exposures in the U.S. (Bulka et al. 2019; Geron et al. 2022).

To address these research gaps, this study examined prospective associations between early-pregnancy exposure to mixtures of essential and nonessential metals and maternal biological aging in late pregnancy. DunedinPACE was prespecified as the primary outcome because it estimates the pace of multisystem physiological decline, expressed as years of biological aging per chronological year, rather than deviations between DNAm-estimated and chronological age. GrimAge2, a mortality- and morbidity-oriented estimator, and the first-generation blood-based Hannum clock were included as complementary secondary outcomes (Belsky et al. 2022; Hannum et al. 2013; Lu et al. 2022). Individual metal associations with each aging measure were also examined to identify metals that may have contributed disproportionately to the mixture associations and to provide effect estimates that could be interpreted alongside the mixture findings. We hypothesized that higher exposure to essential metals (Co, Cu, Mo, and Zn) would be associated with a slower pace of biological aging and lower epigenetic age acceleration, whereas higher exposure to nonessential metals (Sb, Ba, Cs, Ni, Sn, Tl, As, Cd, and Hg) would be associated with a faster pace of biological aging and greater epigenetic age acceleration.

## 2. Methods

### 2.1. Study Population

The Maternal and Developmental Risks from Environmental and Social Stressors (MADRES) study is a prospective cohort of predominantly low-income Hispanic/Latina pregnant individuals residing in urban Los Angeles, CA (Bastain et al. 2019). From 2015–2023, the MADRES study recruited and enrolled 1,065 pregnant individuals from four prenatal care centers. Eligibility criteria included age ≥18 years, a singleton pregnancy, <30 completed weeks of gestation at enrollment, no current incarceration, and fluency in English or Spanish. Participants who enrolled prior to 20 weeks’ gestation attended two in-person clinic visits, one in early pregnancy and one in late pregnancy. Meanwhile, during mid-pregnancy, participants completed questionnaires by phone. Participants who enrolled after 20 weeks’ gestation completed only the visit in late pregnancy. During each visit, participants provided data through interviewer-administered questionnaires in their preferred language, along with blood and urine biospecimens. The University of Southern California Institutional Review Board approved the study (HS-15-00498; approval date: October 19, 2015). All participants provided informed consent before enrollment.

### 2.2. Urinary Metal Measurements

During the first in-clinic visit, study participants provided spot urine samples that were collected in a 90-mL sterile specimen container. The median (range) gestational age (GA) at collection was 13.0 (5.3–21.9) weeks. Samples were transported on ice to the laboratory within 1 h for processing. Aliquots (1.5 mL) were then stored at −80 °C in sterile cryovials. Urinary metals were measured by inductively coupled plasma mass spectrometry at NSF International (Ann Arbor, MI) as part of the National Institute of Environmental Health Sciences (NIEHS) Children’s Health Exposure Analysis Resource (CHEAR) laboratory consortium, with quality review by the CHEAR Lab Hub, as previously described (Howe et al. 2021).

The laboratory panel included 21 metals/metalloids, of which 13 were included in the analysis based on two criteria: at least 60% of concentrations were above the limit of detection (LOD), and urine was considered an appropriate matrix for exposure assessment (Heitland and Köster 2006). The included metals were classified as essential (Co, Cu, Mo, Zn) or nonessential (Sb, Ba, Cs, Ni, Sn, Tl, As, Cd, Hg) based on biological relevance (Saad et al. 2014). Among the included metals, the proportion of samples below the LOD ranged from 0% (Zn, Ba, and Cs) to 35.1% (Sb). Metal values below the LOD were replaced with LOD/√2. Metal concentrations were then adjusted for specific gravity (SG), as measured by an Atago refractometer, to account for urine dilution using the standard formula: A_c_=A x [(SG_mean_-1)/(SG-1)], where A_c_ is the SG-adjusted metal concentration, SG_mean_ = the mean SG value for the study sample, and SG = participant-specific SG value (Boeniger et al. 1993). Metal values were then natural log-transformed to address skewness and standardized to facilitate interpretation of the findings.

### 2.3. Maternal Blood DNA Methylation Measurements

Although maternal blood samples were collected in early and late pregnancy, only late-pregnancy samples were used in the primary analyses (median GA [range]: 31.9 [29.0–38.0]) to preserve the temporal sequence between early-pregnancy urinary metal concentrations and subsequent DNAm-based aging. Blood was collected in EDTA tubes (BD #366643) and immediately transported on ice to the laboratory, where they were stored at −80 °C within 1 hour of collection. Samples (10 mL) were centrifuged and peripheral blood mononuclear cells were isolated. DNA was extracted using the AllPrep DNA kit (Qiagen), bisulfite-converted using the EZ DNAm Kit (Zymo Research), and DNAm was quantified using the Illumina Infinium HumanMethylationEPIC (850K) assay according to the manufacturer’s protocol (unmodified).

Quality control and normalization were performed using the minfi Bioconductor package, as previously described (Mohazzab-Hosseinian et al. 2026). Probes with poor detection p-values and polymorphic or cross-reactive probes were removed. Samples were evaluated for excessive poor-detection probes, discordance between reported and DNAm-predicted sex, low median probe intensity (<10.5), and outliers identified using multidimensional scaling. Background and dye-bias corrections, followed by quantile normalization, were applied to the retained samples.

### 2.4. Maternal DNAm Biomarkers of Age

DunedinPACE is a third-generation, blood-based DNA methylation measure developed to estimate the pace of multisystem physiological decline, expressed as years of biological aging per chronological year (Belsky et al. 2022). DunedinPACE values were generated using the publicly available DunedinPACE software at https://github.com/danbelsky/DunedinPACE. Because no established epigenetic aging measure was developed specifically for pregnancy, we also evaluated two blood-based measures with distinct training targets: GrimAge2, a second-generation mortality- and morbidity-oriented estimator that incorporates DNAm surrogates for smoking and mortality-associated plasma proteins, with additional components related to C-reactive protein and hemoglobin A1c (Lu et al. 2022); and Hannum, a first-generation clock trained to predict chronological age (Hannum et al. 2013). GrimAge2 and Hannum were estimated using the publicly available Clock Foundation DNAm Age Calculator (https://dnamage.clockfoundation.org), which implements the published algorithms for both epigenetic clocks. Residuals from regressing DNAm age on chronological age were then extracted from the full methylation sample to represent maternal EAA; positive and negative values reflect greater and lower maternal epigenetic age acceleration than expected given the individual’s chronological age, respectively. These secondary measures were included to capture complementary dimensions of epigenetic aging and facilitate comparison with prior metal-mixture studies (Boyer et al. 2023; Xiao et al. 2021). All three aging measures were standardized to facilitate interpretation of the results.

### 2.5. Covariates

Electronic medical records and staff-administered questionnaires were used to ascertain relevant maternal characteristics, including ethnicity and nativity (non-Hispanic, U.S.-born Hispanic/Latina, foreign-born Hispanic/Latina), chronological age at the time of blood biospecimen collection (years), pre-pregnancy BMI (kg/m^2^), total annual household income (<$30,000, ≥$30,000, don’t know). GA at blood collection in late pregnancy was derived from the biospecimen collection date using a hierarchy of ultrasound, medical record, and last menstrual period estimates. Finally, leukocyte cell-type proportions (CD8+ T cells, CD4+ T cells, natural killer cells, B cells, and monocytes) were estimated from normalized DNAm data using reference-based deconvolution implemented in the minfi R package with the FlowSorted.Blood.EPIC reference panel (Aryee et al. 2014; Houseman et al. 2012; Salas et al. 2022).

### 2.6. Statistical Analysis

For this analysis, we restricted the sample to MADRES participants with complete data for all required measures, including DNA methylation assessed in late pregnancy and urinary metals and questionnaire data collected in early pregnancy. Of the participants with available data across the contributing study datasets, 131 met all inclusion criteria and comprised the final analytic sample (**Supplementary Figure S1**). All analyses were performed in R (version 4.5.2).

#### 2.6.1. Summary Statistics

We summarized baseline characteristics using means (SDs) for continuous variables and proportions (%) for categorical variables. Because of substantial skewness in SG-adjusted metal values, we report median concentrations and their IQRs. Spearman correlation coefficients among individual metals were also estimated and plotted (**Figure 1**).

**Figure 1.**
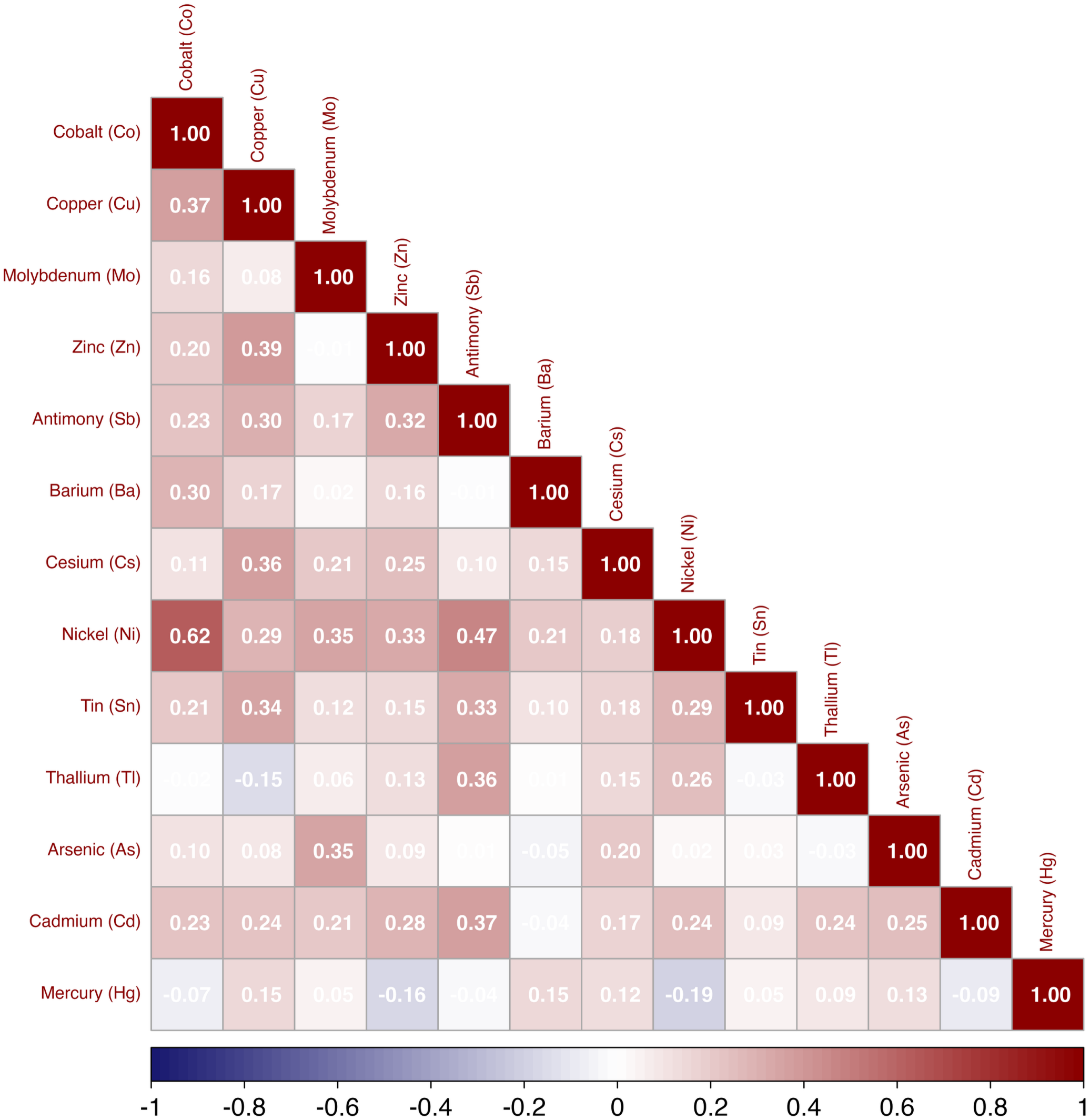
Correlation plot of pairwise metal-by-metal Spearman correlation coefficients. Urinary metals were measured in early-pregnancy spot urine samples among participants (n = 131) in the Maternal and Developmental Risks from Environmental and Social Stressors (MADRES) study. Metals were specific-gravity–adjusted, natural log-transformed, and scaled, in that order.

#### 2.6.2. Bayesian Kernel Machine Regression (BKMR)

BKMR is a nonparametric mixture method that flexibly models relationships between multiple exposures and a particular outcome, identifies important mixture components, accounts for multicollinearity among exposures, and estimates nonlinear and nonadditive exposure-response relationships (Bobb et al. 2018). To address skewness and facilitate comparisons, we included metals as natural log-transformed and scaled continuous model inputs. We performed 100,000 Markov chain Monte Carlo (MCMC) iterations, discarding the first 50,000 as burn-in, with hierarchical variable selection for prespecified groups of essential (Co, Cu, Mo, Zn) and nonessential (Sb, Ba, Cs, Ni, Sn, Tl, As, Cd, Hg) metals. Trace plots were inspected to assess model convergence and stability.

For each DNAm biomarker of epigenetic age, we present: 1) posterior inclusion probabilities (PIPs), which indicate the relative contribution of a mixture component to the outcome for each metal group and metal component within each group (Boyer et al. 2023); 2) overall mixture associations estimated by jointly fixing all metal concentrations at each decile from the 10th through the 90th percentile, relative to the 50th percentile; 3) univariate exposure–response plots that estimate the shape of the exposure–response relationship between individual metals and each biological age biomarker, fixing all other metals at their median values; 4) single-metal effect estimates representing the estimated difference in each late-pregnancy DNAm biomarker when a given metal is increased from its 25th to its 75th percentile, with all other metal concentrations fixed at their 25th, 50th, or 75th percentiles; and 5) bivariate response plots illustrating pairwise interactions among metals with high measure-specific PIPs; for each metal pair, we plot the response function for the first metal while holding the second metal fixed at its 25th, 50th, and 75th percentiles.

Because contrasting metal associations with DNAm-based aging measures may be less clear in mixtures that include both groups, we also performed separate BKMR models for essential and nonessential metals, adjusting for the metals belonging to the other group. For these models, we present overall mixture associations with each maternal DNAm aging measure separately for the essential and nonessential metal mixtures. All models were adjusted for maternal chronological age at biospecimen collection, estimated cell-type proportions in late pregnancy (CD4T, CD8T, NK, B cells, and monocytes), GA at blood biospecimen collection in late pregnancy, household income, ethnicity and nativity, and pre-pregnancy BMI. Estimates and 95% credible intervals (CrIs) were obtained from the posterior distributions. Under the specified model assumptions, the 95% CrIs represent the range of parameter values with 95% posterior probability given the observed data. CrIs that included the null were interpreted as indicating limited evidence for an association rather than evidence of no association.

#### 2.6.3. Supplementary Analyses

To complement the primary BKMR mixture analyses, multivariable ordinary least squares (OLS) regression was conducted as a supplementary approach, given its ability to yield interpretable metal-specific estimates, provide conventional parametric benchmarks, and facilitate comparison with prior epidemiologic studies. Associations between individual metals and maternal DNAm-estimated biomarkers of epigenetic age in late pregnancy were modeled using continuous exposures in OLS models. Potential departures from linearity were explored by categorizing metal concentrations into quartiles. Statistical inference was based on two-sided *p*-values and 95% confidence intervals. Because the OLS analyses were exploratory, *p*-values were not adjusted for multiple comparisons; findings with *p < 0.05 were* considered nominally statistically significant.

Finally, sensitivity analyses were performed by (1) excluding individuals who reported smoking during pregnancy (n = 3); (2) using nonhierarchical BKMR; and (3) substituting speciated As for total As. Because total As may include arsenobetaine (AsB) and arsenocholine (AsC), which are organic arsenic species derived primarily from dietary sources and are generally considered to have low toxicity, we conducted separate sensitivity analyses using inorganic arsenic (iAs), defined as the sum of arsenite [As(III)] and arsenate [As(V)], and the sum of iAs and its methylated species, defined as the sum of As(III), As(V), monomethylarsonic acid (MMA), and dimethylarsinic acid (DMA). Arsenic speciation was performed by HPLC–ICP-MS using methods previously described in this cohort (Howe et al. 2020), with speciated As data available for 126 of the 131 participants included in the primary analyses. These sensitivity analyses were restricted to those 126 participants and adjusted for the aforementioned covariate set.

## 3. Results

### 3.1. Participant Characteristics and Urinary Metal Concentrations

**Table 1** summarizes baseline sociodemographic characteristics and metal concentrations of study participants (n = 131) in the MADRES cohort study. The mean chronological age at biospecimen collection was 29.5 years (SD = 5.7). The mean maternal DunedinPACE rate was 1.17 (SD = 0.10), which is 17% above the DunedinPACE reference value of 1.0 (one biological year per chronological year). The mean GrimAge2 EAA was 0.88 years (SD = 2.77), indicating an epigenetic age 0.88 years older than expected for chronological age; mean Hannum EAA was −0.16 years (SD = 3.06), indicating an epigenetic age 0.16 years younger than expected. The distributions of maternal DNAm biomarkers of epigenetic age by pregnancy timepoint are presented in **Supplementary Table S1**. Additionally, Pearson correlations among DNAm-based aging biomarkers by pregnancy timepoint are shown in **Supplementary Figure S2**.

**Table 1.** Participant characteristics in the Maternal And Developmental Risks from Environmental and Social Stressors (MADRES) cohort study (n=131)

| Characteristic | Overall |
|---|---|
| Maternal age measures<sup>a</sup> |  |
| Chronological age at blood draw (years) | 29.5 (5.7) |
| DunedinPACE (rate) | 1.17 (0.1) |
| GrimAge2 EAA (years) | 0.88 (2.8) |
| Hannum EAA (years) | -0.16 (3.1) |
| Sociodemographic and other characteristics |  |
| Gestational age at blood draw (weeks) | 31.9 (1.6) |
| Pre-pregnancy body mass index, kg/m<sup>2</sup> | 28.5 (6.4) |
| Ethnicity and nativity |  |
| Non-Hispanic | 27 (20.6) |
| US-born Hispanic | 38 (29.0) |
| Foreign-born Hispanic | 66 (50.4) |
| Annual household income |  |
| < \$30,000 | 63 (48.1) |
| \$30,000 | 36 (27.5) |
| Don’t Know | 32 (24.4) |
| Metal concentrations ( g/L), median (IQR)<sup>b</sup> |  |
| Cobalt (Co) | 0.71 (0.44, 1.00) |
| Copper (Cu) | 12.8 (9.12, 17.0) |
| Molybdenum (Mo) | 54.3 (40.6, 84.0) |
| Zinc (Zn) | 316 (193, 469) |
| Antimony (Sb) | 0.08 (0.06, 0.14) |
| Barium (Ba) | 3.74 (1.58, 7.46) |
| Cesium (Cs) | 6.67 (5.40, 8.75) |
| Nickel (Ni) | 2.97 (2.08, 4.54) |
| Tin (Sn) | 0.48 (0.25, 1.01) |
| Thallium (Tl) | 0.08 (0.04, 0.15) |
| Arsenic (As) | 7.00 (4.57, 11.3) |
| Cadmium (Cd) | 0.15 (0.09, 0.25) |
| Mercury (Hg) | 0.90 (0.61, 1.99) |

Values are means (SDs) and n (%) for continuous and categorical variables, respectively.
<sup>a</sup> DunedinPACE is a third-generation DNA methylation (DNAm)-based age measure developed to estimate the pace of multisystem physiological decline, expressed as years of biological aging per chronological year (Belsky et al., 2022). GrimAge2 is a second-generation DNAm age estimator that incorporates DNAm surrogates for smoking, mortality-associated plasma proteins, components related to C-reactive protein and hemoglobin A1c (Lu et al., 2022); and Hannum is a first-generation DNAm age estimator trained to predict chronological age (Hannum et al., 2013). For GrimAge2 and Hannum, epigenetic age acceleration (EAA) was defined as the residual from regressing DNAm age on chronological age, with positive and negative values indicating older and younger epigenetic age than expected, respectively.
<sup>b</sup> Metal values <LOD were replaced with LOD/√2 and were adjusted for specific gravity (Boeniger et al., 1993).

Study participants had a mean pre-pregnancy BMI of 28.5 kg/m^2^ (SD = 6.4), were predominantly foreign-born Hispanic (50.4%), and nearly half (48.1%) reported annual household incomes below $30,000. Among measured metals, Zn had the highest median (IQR) concentration (316 μg/L; 193–469 μg/L), followed by Mo (54.3 μg/L; 40.6–84.0 μg/L), whereas Sb had the lowest median concentration (0.08 μg/L; 0.06–0.14 μg/L), followed by Tl (0.08 μg/L; 0.04–0.15 μg/L). Sb also had the highest proportion of samples below the LOD (35.1%), followed by Cd (33.6%). **Figure 1** shows a correlation plot of pairwise metal-by-metal Spearman correlation coefficients. Absolute values of statistically significant pairwise correlations ranged from 0.17 to 0.62.

### 3.2. BKMR

Visual inspection of the BKMR trace plots for DunedinPACE, GrimAge2 EAA, and Hannum EAA indicated generally stable posterior sampling without sustained parameter drift (**Supplementary Figures S3–S5)**. Occasional isolated excursions were observed, but no major convergence problems were evident.

**Table 2** presents PIPs from hierarchical multivariable BKMR models including prespecified essential and nonessential metals as a mixture. Group-level PIPs for DunedinPACE indicated greater posterior support for the importance of nonessential metals (0.59) versus essential metals (0.36), while GrimAge2 showed similar support for both groups (essential: 0.53; nonessential: 0.51), and Hannum showed greater posterior support for essential (0.95) than nonessential (0.45) metals. Within-group PIPs for DunedinPACE were low-to-moderate and similar in magnitude, with the highest values observed for Cu (0.40), Hg (0.32), Tl (0.27), and Zn (0.24). For Hannum EAA, Zn showed the highest within-group PIP (0.87), whereas Cu had a substantially lower PIP (0.10).

**Table 2.** Group and within-group posterior inclusion probabilities by DNA methylation-based age measure in MADRES (n=131)

| Metal group |  | DNAm Age Measure |  |  |  |  |  |
|  |  | DunedinPACE<sup>a</sup> |  | GrimAge2 EAA<sup>b</sup> |  | Hannum EAA<sup>b</sup> |  |
|---|---|---|---|---|---|---|---|
|  |  | Group | Component | Group | Component | Group | Component |
| Essential | Cobalt (Co) | 0.36 | 0.18 | 0.53 | 0.25 | 0.95 | 0.02 |
|  | Copper (Cu) |  | 0.40 |  | 0.25 |  | 0.10 |
|  | Molybdenum (Mo) |  | 0.18 |  | 0.22 |  | 0.02 |
|  | Zinc (Zn) |  | 0.24 |  | 0.29 |  | 0.87 |
| Nonessential | Antimony (Sb) | 0.59 | 0.07 | 0.51 | 0.09 | 0.45 | 0.07 |
|  | Barium (Ba) |  | 0.08 |  | 0.07 |  | 0.08 |
|  | Cesium (Cs) |  | 0.05 |  | 0.12 |  | 0.06 |
|  | Nickel (Ni) |  | 0.05 |  | 0.08 |  | 0.14 |
|  | Tin (Sn) |  | 0.04 |  | 0.19 |  | 0.12 |
|  | Thallium (Tl) |  | 0.27 |  | 0.16 |  | 0.08 |
|  | Arsenic (As) |  | 0.04 |  | 0.08 |  | 0.08 |
|  | Cadmium (Cd) |  | 0.08 |  | 0.12 |  | 0.08 |
|  | Mercury (Hg) |  | 0.32 |  | 0.10 |  | 0.29 |

Group and within-group PIPs indicate the relative contribution of each group and group-specific component to the outcome; PIPs were calculated using hierarchical multivariable Bayesian kernel machine regression (BKMR) models including prespecified essential and nonessential metals as a mixture and adjusting for chronological age at blood biospecimen collection, estimated cell type proportions (CD8T, CD4T, NK, B cells, and monocytes), gestational age at blood biospecimen collection, ethnicity/nativity, household income, and pre-pregnancy body mass index. Abbreviations: MADRES, Maternal And Developmental Risks from Environmental and Social Stressors
<sup>a</sup> DunedinPACE is a third-generation DNA methylation (DNAm)-based age measure developed to estimate the pace of multisystem physiological decline, expressed as years of bi ological aging per chronological year (Belsky et al., 2022).
<sup>b</sup> GrimAge2 is a second-generation epigenetic age estimator that incorporates DNAm surrogates for smoking and mortality-associated plasma proteins, as well as components related to C-reactive protein and hemoglobin A1c (Lu et al., 2022); and Hannum is a first-generation DNAm age estimator trained to predict chronological age (Hannum et al., 2013). For GrimAge2 and Hannum, epigenetic age acceleration (EAA) was defined as the residual from regressing DNAm age on chronological age, with positive and negative values indicating older and younger epigenetic age than expected, respectively.

**Figure 2** shows overall associations of metal mixtures with maternal DNAm–based aging measures in late pregnancy for (A) the hierarchical all-metals mixture, (B) the essential-metal mixture, and (C) the nonessential-metal mixture. In the all-metals mixture model (**Figure 2A**), setting all mixture components jointly at the 60th, 70th, and 80th percentiles, relative to the 50th percentile, was associated with progressively faster DunedinPACE: 0.10 SD (95% CrI: 0.01, 0.19), 0.21 SD (95% CrI: 0.02, 0.39), and 0.29 SD (95% CrI: 0.01, 0.57), respectively.

**Figure 2.**
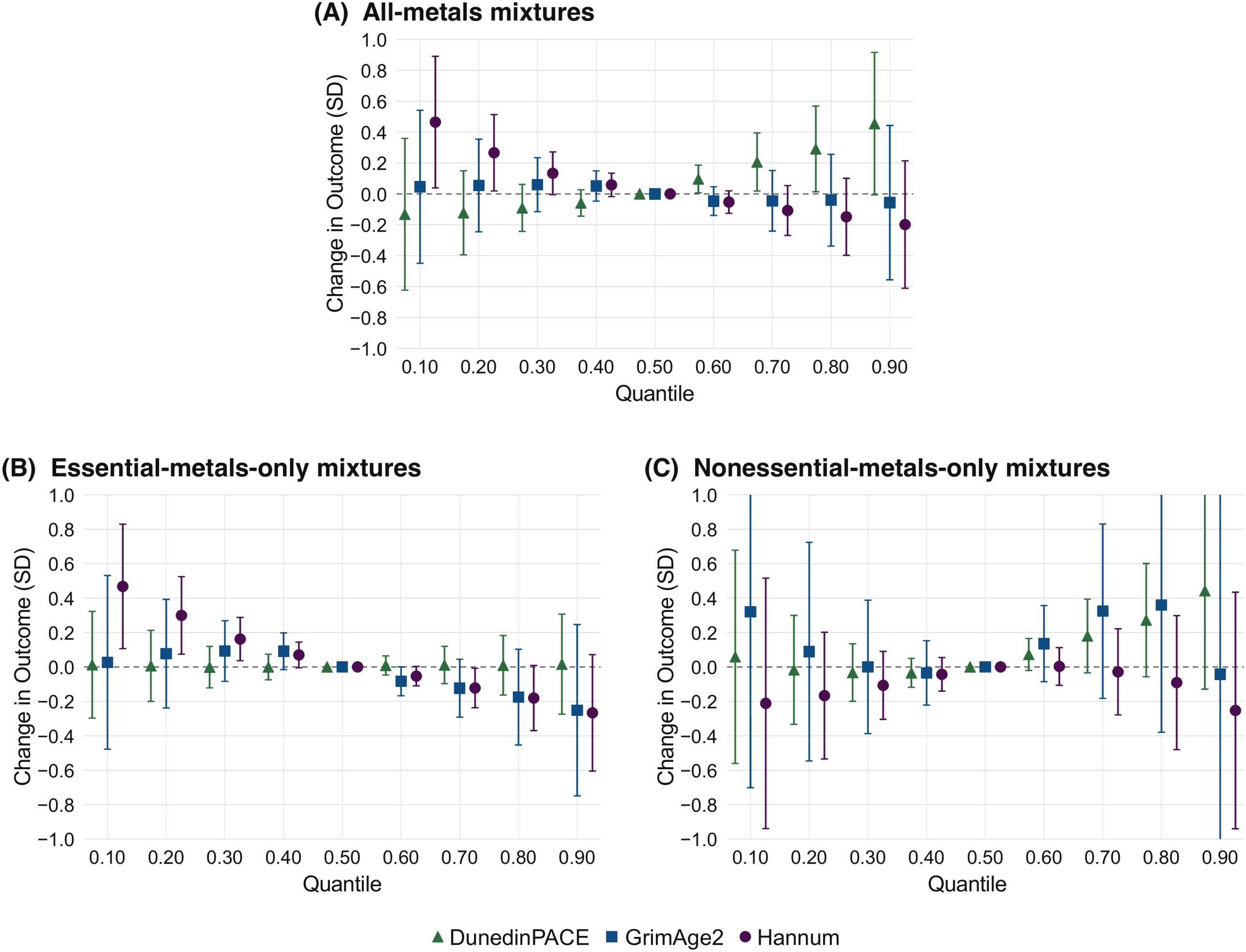
Overall associations of metal mixtures with three maternal DNA methylation–based aging measures in late pregnancy (n=131). Overall mixture associations with DunedinPACE, GrimAge2 epigenetic age acceleration (EAA), and Hannum EAA were estimated separately using Bayesian kernel machine regression (BKMR) for three metal mixture specifications: (A) all metals, modeled hierarchically with essential and nonessential metals specified as predefined groups; (B) the essential metal mixture (Co, Cu, Mo, Zn), adjusted for nonessential metals; and (C) the nonessential metal mixture (Sb, Ba, Cs, Ni, Sn, Tl, As, Cd, Hg), adjusted for essential metals. For each mixture, point estimates represent the estimated standard-deviation change in each aging measure when all component metals were jointly fixed at each decile from the 10th through the 90th percentile, relative to all components fixed at the 50th percentile; error bars represent 95% credible intervals. All models incorporated variable selection and used 100,000 Markov chain Monte Carlo iterations, with the first 50,000 discarded as burn-in. Models were adjusted for maternal chronological age and gestational age at late-pregnancy biospecimen collection, estimated cell type proportions (CD8T, CD4T, NK, B cells, and monocytes), ethnicity/nativity, household income, and pre-pregnancy body mass index. In panel C, intervals that extend beyond the displayed range are truncated at the axis limits.

Conversely, setting all components at the 10th and 20th percentiles, rather than the 50th percentile, was associated with higher Hannum EAA: 0.46 SD (95% CrI: 0.04, 0.89) and 0.27 SD (95% CrI: 0.02, 0.51), respectively. GrimAge2 showed little evidence of an overall mixture association. In the essential-metal mixture model (**Figure 2B**), setting all components at the 10th, 20th, and 30th percentiles, relative to the 50th percentile, was associated with higher Hannum EAA: 0.47 SD (95% CrI: 0.11, 0.83), 0.30 SD (95% CrI: 0.07, 0.52), and 0.16 SD (95% CrI: 0.04, 0.29), respectively. Conversely, setting all essential metals at the 70th percentile, relative to the 50th percentile, was associated with lower Hannum EAA (−0.12 SD; 95% CrI: −0.24, −0.01). DunedinPACE and GrimAge2 showed little evidence of associations with the essential-metal mixture. No clear overall mixture associations were observed for the nonessential-metal mixture (**Figure 2C**).

**Figures 3 and 4** present metal-specific associations with maternal DNAm-based aging measures while holding all other metals at specified percentiles. For the secondary Hannum EAA outcome, higher Zn concentrations were associated with lower maternal EAA at the upper end of the exposure distribution when all other metals were held at their medians (**Figure 3**). Consistent with this pattern, increasing Zn from the 25th to the 75th percentile was associated with lower Hannum EAA when all other metals were jointly fixed at their 25th, 50th, and 75th percentiles: −0.31 SD (95% CrI: −0.53, −0.09), −0.30 SD (95% CrI: −0.50, −0.09), and −0.28 SD (95% CrI: −0.50, −0.06), respectively (**Figure 4**). No other metal-specific IQR contrasts had 95% CrIs that excluded the null. There was also no visual evidence of metal–metal interactions for any DNAm-estimated aging measure (**Figure 5**).

**Figure 3.**
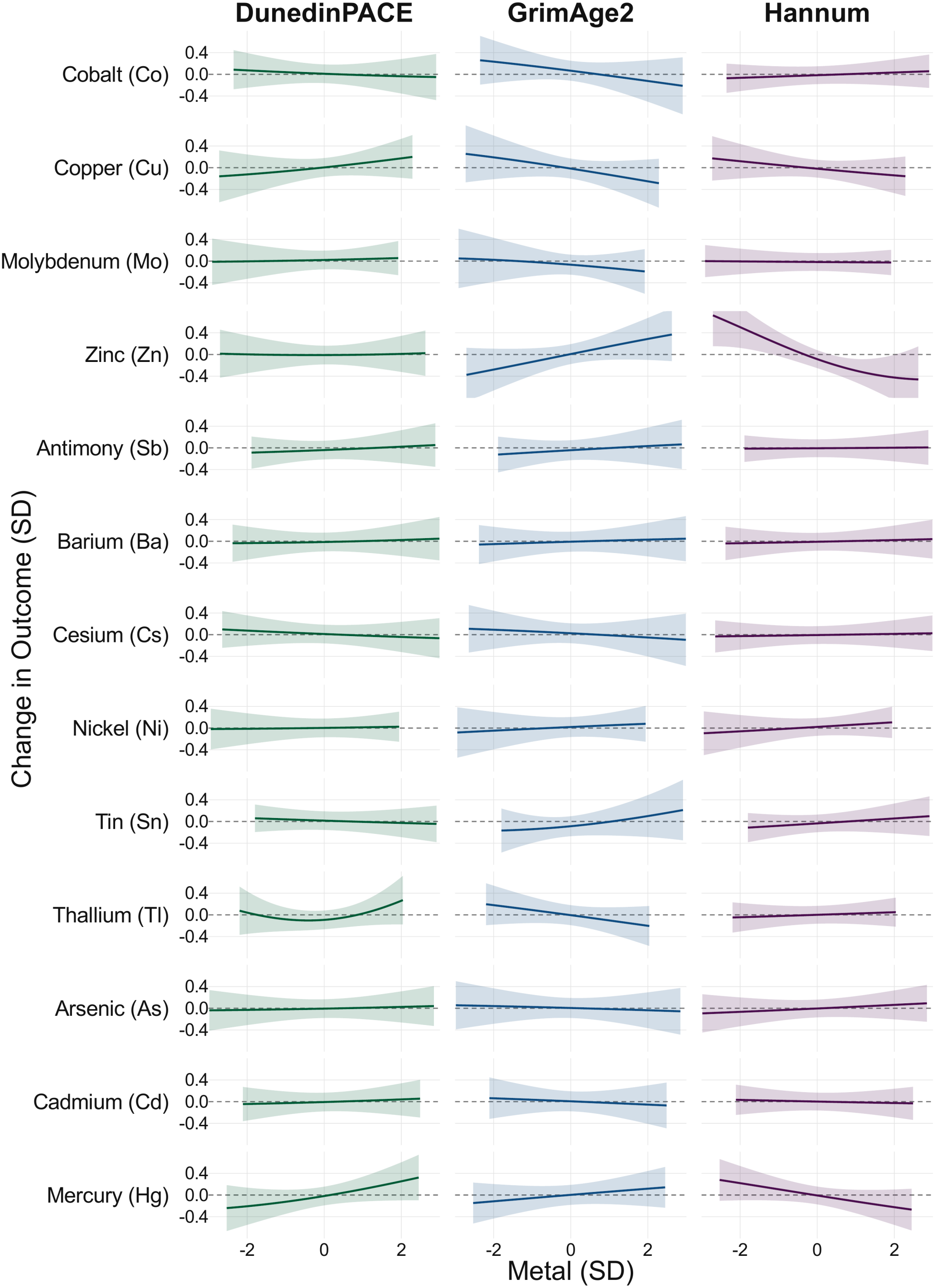
Metal-specific exposure-response functions for each maternal DNA methylation-based aging measure in late pregnancy (n = 131). For each DNAm age measure (DunedinPACE, GrimAge2 epigenetic age acceleration [EAA], and Hannum EAA), separate hierarchical Bayesian kernel machine regression (BKMR) models were performed that simultaneously included all 13 metals, with four essential metals (Co, Cu, Mo, Zn) and nine nonessential metals (Sb, Ba, Cs, Ni, Sn, Tl, As, Cd, Hg) prespecified as two exposure groups. Curves represent posterior mean exposure-response functions, expressed in standard-deviation units of the outcome, across the observed standardized range of each metal while holding the other 12 metals at their medians. Models included variable selection and were run for 100,000 Markov chain Monte Carlo iterations, with the first 50,000 iterations discarded as burn-in. Models were adjusted for maternal chronological age and gestational age at late-pregnancy biospecimen collection, estimated cell type proportions (CD8T, CD4T, NK, B cells, and monocytes), ethnicity/nativity, household income, and pre-pregnancy body mass index.

**Figure 4.**
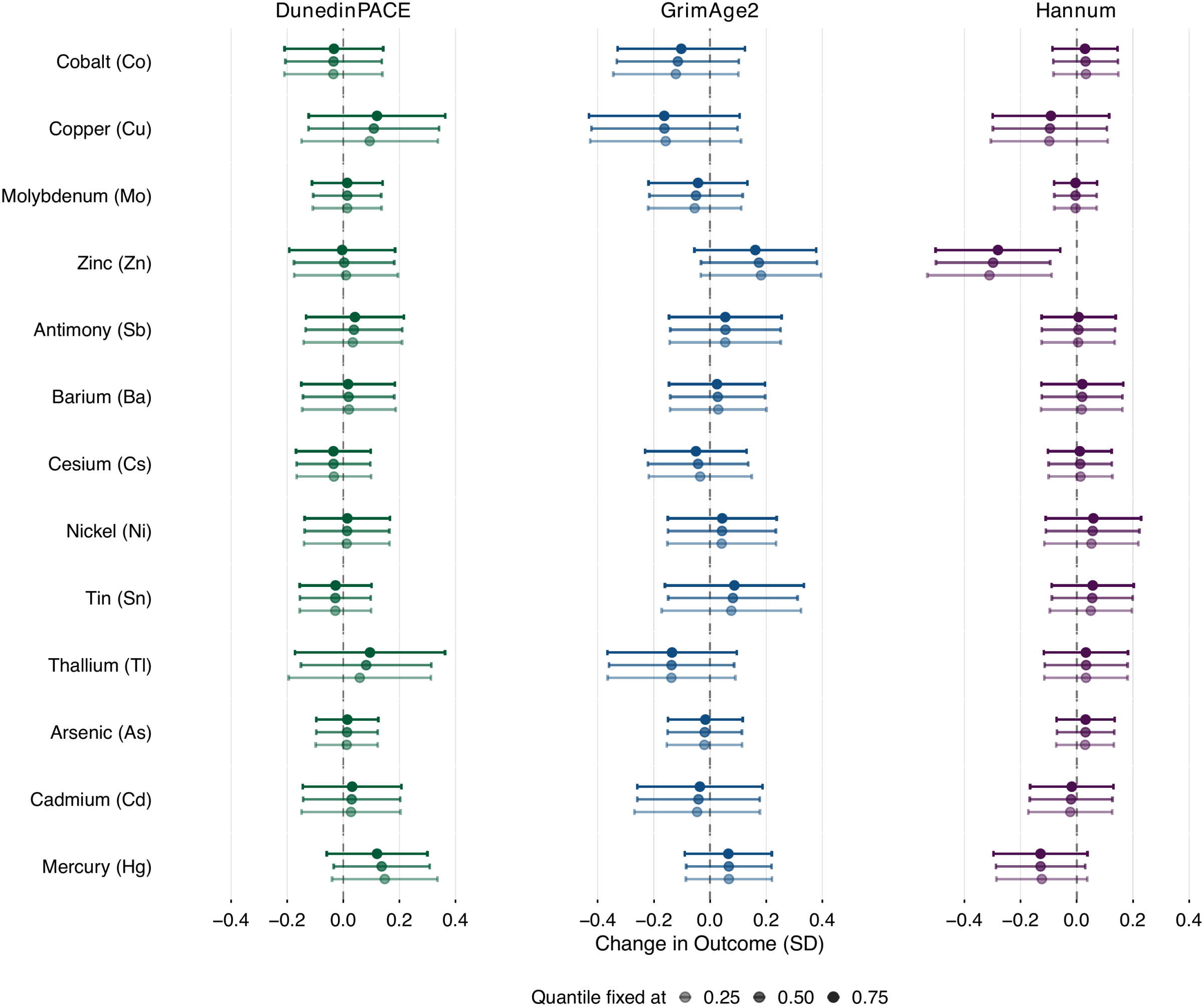
Metal-specific associations comparing high-versus-low metal concentrations for each maternal DNA methylation–based aging measure in late pregnancy (n = 131). For each DNAm age measure (DunedinPACE, GrimAge2 epigenetic age acceleration [EAA], and Hannum EAA), separate hierarchical Bayesian kernel machine regression (BKMR) models were performed that simultaneously included all 13 metals, with four essential metals (Co, Cu, Mo, and Zn) and nine nonessential metals (Sb, Ba, Cs, Ni, Sn, Tl, As, Cd, and Hg) prespecified as two exposure groups. Point estimates (and horizontal lines) represent posterior mean differences (95% credible intervals) in the outcome, expressed in standard-deviation units, associated with increasing each metal concentration from its 25th to its 75th percentile while holding the other 12 metals at their 25th, 50th, or 75th percentiles. Within each outcome-specific color, lighter, medium, and darker shades denote estimates with the other metals fixed at their 25th, 50th, and 75th percentiles, respectively. Models included variable selection and were run for 100,000 Markov chain Monte Carlo iterations, with the first 50,000 iterations discarded as burn-in. Models were adjusted for maternal chronological age and gestational age at late-pregnancy biospecimen collection, estimated cell type proportions (CD8T, CD4T, NK, B cells, and monocytes), ethnicity/nativity, household income, and pre-pregnancy body mass index.

**Figure 5.**
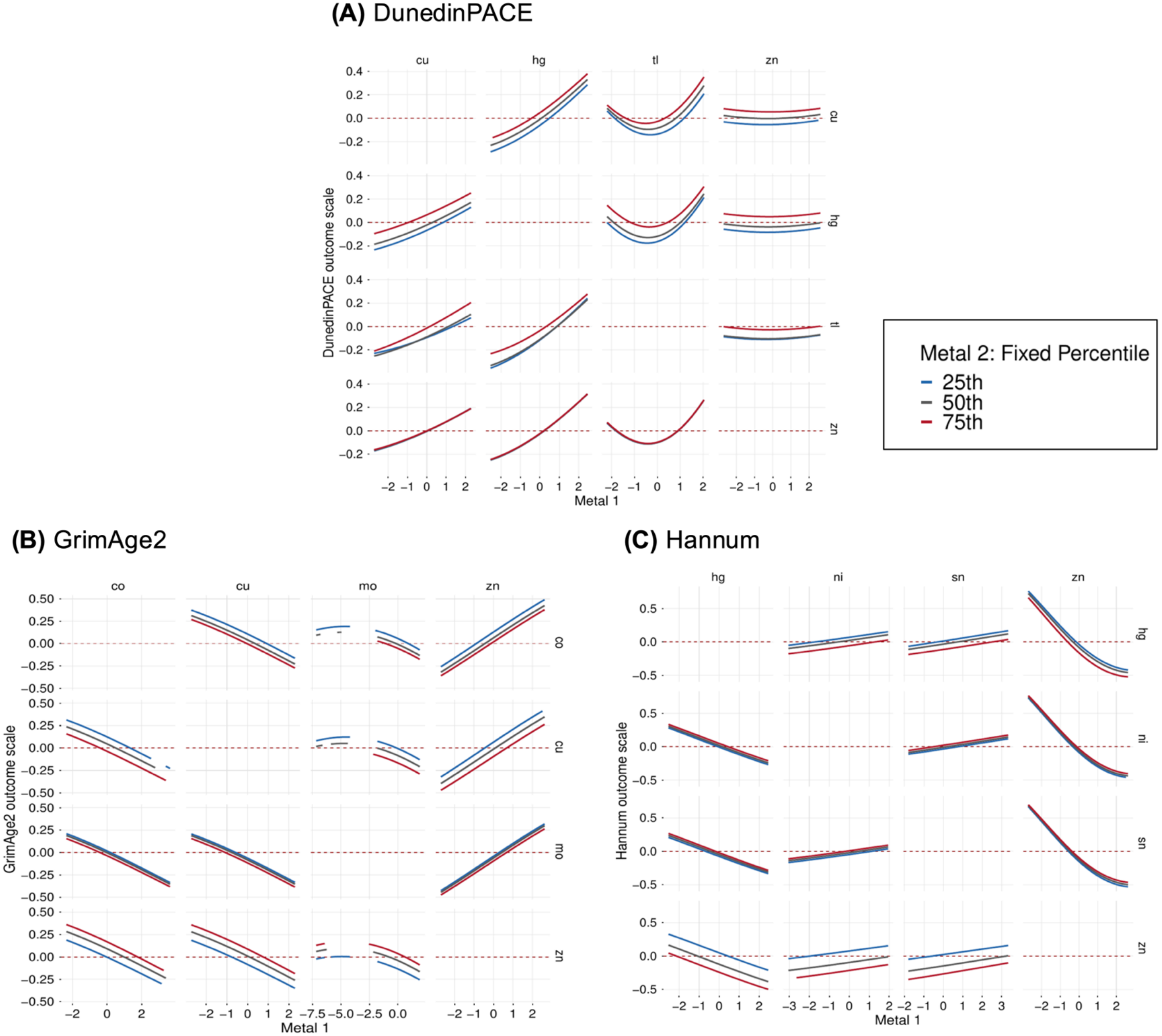
Sliced pairwise interaction plots from Bayesian kernel machine regression (BKMR) models of prenatal metal mixtures and maternal epigenetic aging measures (n = 131). Panels show pairwise exposure–response functions from the hierarchical all-metals BKMR models for (A) DunedinPACE, (B) GrimAge2 epigenetic age acceleration (EAA), and (C) Hannum EAA. For each pair of metals, the exposure–response function for Metal 1 is plotted while Metal 2 is fixed at its 25th (blue), 50th (gray), or 75th (red) percentile. The metals displayed were those selected for interaction screening based on conditional posterior inclusion probabilities: Cu, Hg, Tl, and Zn for DunedinPACE; Co, Cu, Mo, and Zn for GrimAge2; and Hg, Ni, Sn, and Zn for Hannum. Greater divergence, nonparallelism, or crossing of the percentile-specific curves suggests potential pairwise interaction, whereas approximately parallel curves provide less evidence of interaction. Blank diagonal cells represent comparisons of a metal with itself. Abbreviations: BKMR, Bayesian kernel machine regression; Co, cobalt; Cu, copper; Hg, mercury; Mo, molybdenum; Ni, nickel; Sn, tin; Tl, thallium; Zn, zinc.

### 3.3. Supplementary Findings

**Supplementary Figures S6 and S7** display individual metal–aging measure associations from multivariable models for each DNAm-based aging measure. A 1-SD higher Hg concentration was nominally associated with faster DunedinPACE (β = 0.17 SD; 95% CI: 0.01, 0.32), whereas a 1-SD higher Zn concentration was nominally associated with lower Hannum EAA (β = −0.25 SD; 95% CI: −0.40, −0.09; see **Supplementary Figure S6**). No other associations with DunedinPACE or Hannum were nominally statistically significant, and no GrimAge2 associations were nominally statistically significant. For Zn, findings from the quartile-based analysis were directionally consistent with those from the continuous analysis, although most quartile-based associations were not statistically significant (see **Supplementary Figure S7**).

In sensitivity analyses, estimated associations moved away from the null after excluding smokers, and nonhierarchical BKMR results were generally consistent with the primary findings; substituting iAs for total As did not materially alter the primary BKMR results (**Supplementary Figure S8**). In the smaller As-speciation subsample, however, 1-SD higher concentrations of As(V) and inorganic arsenic (iAs) were each nominally associated with faster DunedinPACE (β = 0.17 SD; 95% CI: 0.04, 0.31 and β = 0.17 SD; 95% CI: 0.03, 0.30, respectively). No other individual As species or summed As species measures were nominally associated with DunedinPACE, and no nominally significant associations were observed for GrimAge2 or Hannum EAA (see **Supplementary Table S2**).

## 4. Discussion

Associations between early-pregnancy urinary metal mixtures and maternal DNAm-based aging in late pregnancy varied across epigenetic aging measures. Jointly setting the 13-metal mixture above the median was associated with progressively faster DunedinPACE. However, neither the essential-metal nor the nonessential-metal mixture showed a clear overall association with DunedinPACE, indicating that the all-metals finding should not be attributed to either metal group alone. In contrast, Hannum EAA showed an inverse pattern with the essential-metal mixture: lower joint essential-metal concentrations were associated with higher EAA, while the 70th percentile of the essential-metal mixture was associated with lower EAA than the median. The essential-metal group had high posterior support for Hannum (group PIP = 0.95), with Zn accounting for most of the within-group signal (PIP = 0.87). Meanwhile, an interquartile-range increase in Zn was associated with approximately 0.28–0.31 SD lower Hannum EAA when the other metals were jointly fixed at their 25th, 50th, or 75th percentiles. There was no strong evidence of a GrimAge2 EAA association in mixture or metal-specific analyses, and no clear metal–metal interactions were identified.

The all-metal DunedinPACE finding is directionally consistent with evidence from nonpregnant adults that metal co-exposures can be associated with a faster pace of biological aging. In the Strong Heart Study, the nonessential-metal mixture was associated with faster DunedinPACE and greater GrimAge acceleration (Boyer et al. 2023), and a 2025 NHANES analysis similarly reported faster GrimAge-, GrimAge2-, and DunedinPoAm-based aging with a urinary heavy-metal mixture (Wang et al. 2025). Our results differ in an important respect: the nonessential-metal mixture was not clearly associated with DunedinPACE, despite a higher group PIP for nonessential than essential metals from the all-metals mixture (0.59 vs. 0.36; Table 2). This pattern may reflect the combined contribution of several modest metal-specific signals distributed across both prespecified groups rather than a dominant group-level association; within-group PIPs were distributed across Cu, Hg, Tl, and Zn, and no clear pairwise interactions were evident. However, Supplementary OLS analyses identified a nominally positive association for Hg (β = 0.17 SD; 95% CI: 0.01, 0.32) with DunedinPACE (**Supplementary Figure S6**); the inorganic-As sensitivity OLS model likewise yielded a positive association (β = 0.17 SD; 95% CI: 0.03, 0.30). Accordingly, Hg and iAs are plausible contributors that warrant follow-up, not established explanations for the all-metal result. Findings from nonpregnant populations may not generalize to pregnancy and could contribute to differences between our results and those of prior cohorts.

Differences across DunedinPACE, GrimAge2, and Hannum are not necessarily contradictory. DunedinPACE estimates the pace of biological aging, whereas GrimAge2 and Hannum EAA quantify deviations in DNAm-estimated age from that expected based on chronological age. More broadly, epigenetic aging measures differ in their training targets, the clinical and physiological information used to construct those targets, and their CpG composition; they may therefore capture distinct, albeit overlapping, dimensions of biological aging (Belsky et al. 2022; Hannum et al. 2013; Liu et al. 2020; Lu et al. 2022). These distinctions may be particularly consequential during pregnancy, when leukocyte composition, DNA methylation, inflammatory activity, and oxidative stress change substantially across gestation, potentially altering the biological signals captured by some measures relative to others (Dye et al. 2024; Panelli et al. 2025; Ryan et al. 2024; Zhang et al. 2024). In **Supplementary Table S1**, mean DunedinPACE and GrimAge2 EAA were higher in late than in early pregnancy, whereas mean Hannum EAA was slightly lower.

Relatedly, heterogeneous metal-aging associations have been reported across clocks and populations (Boyer et al. 2023; Fadadu et al. 2025; Xiao et al. 2021), suggesting metal exposures may map onto specific dimensions of biological aging rather than a single generalized epigenetic-aging phenotype. That said, because none of these measures were developed or validated specifically for pregnancy, the clinical meaning of short-term differences in clock values during gestation remains uncertain.

Our findings are directionally consistent with some findings from prior DNAm-aging literature evaluating essential and nonessential metal mixtures; however, the direction and contributing metals have varied across aging measures and populations (Boyer et al. 2023; Bozack et al. 2024; Huff et al. 2025; Xiao et al. 2021). For Hannum in the present study, the essential-metal group had the strongest posterior support and Zn was the dominant component; higher Zn was consistently associated with lower Hannum EAA across background mixture levels, consistent with prior work linking Zn to lower EAA (Xiao et al. 2021). The broader literature provides partial but not uniform support for an inverse essential-metal signal. In Project Viva, an essential-metal exposure factor and individual Cu, Mn, and Zn measures were associated with lower offspring EAA at birth in selected analyses (Bozack et al. 2024), and the Strong Heart Study reported lower epigenetic aging for an essential-metal mixture; however, individual Zn associations in that adult cohort were not uniformly inverse across clocks (Boyer et al. 2023). That said, these findings may not generalize to pregnancy. Zn participates in immune regulation, oxidative-stress defense, DNA synthesis, cell signaling, and biological processes relevant to DNA methylation (Patil et al. 2023), and pregnancy-related immune and inflammatory remodeling may influence the methylation signatures captured by Hannum. This proposed mechanism is biologically plausible but remains speculative (Azimi et al. 2022).

Urinary Zn reflects not only intake but also absorption, distribution, excretion, supplementation, and pregnancy-related physiology; diet and supplements are recognized sources of metal exposure (Milanković et al. 2024). The inverse Hannum association should therefore be interpreted as an observational signal requiring replication, not as evidence that increasing Zn intake or supplementation would slow maternal aging.

Several design and analytic features strengthen the contribution of this study. First, metals were measured in early pregnancy before the late-pregnancy DNAm outcomes, establishing temporal ordering. Use of hierarchical and nonhierarchical BKMR together with complementary OLS analyses provided methodologic triangulation. We also evaluated a diverse panel of 13 urinary metals spanning essential and nonessential groups. Finally, this study extends the metal-mixture and DNAm-aging literature to maternal aging during pregnancy, a comparatively understudied life stage. Future work is needed to verify these findings.

Important limitations temper interpretation. The analytic sample was modest (n = 131) relative to the number of mixture components, limiting precision and power to characterize nonlinearities, interactions, and effects at the tails of the exposure distributions. Additionally, a single spot urine sample may not represent longer-term exposure for metals with substantial within-person variability, and urinary concentrations reflect both external exposure and absorption, metabolism, and excretion. Diet and dietary supplements are important sources of both essential and nonessential metals (Milanković et al. 2024). Although we measured whether supplementation was reported during pregnancy, the vast majority of participants indicated supplement use, which substantially limited our ability to assess variation by supplementation status or to adjust for it meaningfully and precluded detailed evaluation of specific supplement types or formulations. Therefore, residual confounding by diet, prenatal supplement composition, other environmental exposures, and correlated health behaviors remains possible. Finally, because these DNAm markers were not designed for pregnancy, dramatic fluctuations in epigenetic clocks observed in and after pregnancy may reflect shifts in predictive signal rather than true underlying aging mechanisms (Pham et al. 2024).

Future research should prioritize larger pregnancy cohorts with repeated metal measurements, repeated DNAm assessment across gestation and postpartum, and exposure-source information such as diet, supplement formulation, and metal speciation. Repeated postpartum assessment would be particularly informative for distinguishing exposure-related perturbations that track with transient pregnancy physiology from changes that persist after recovery. Until such evidence is available, the public health relevance of these results is primarily etiologic: they support considering metal co-exposures when studying maternal biological aging, but they do not establish clinical risk, causal benefit or harm from individual metals, or a basis for modifying micronutrient supplementation.

## 5. Conclusion

In a predominantly low-income Hispanic/Latina pregnant population, associations of early-pregnancy urinary metal mixtures with maternal DNAm-based aging in late pregnancy differed across aging measures. In BKMR, jointly setting all 13 metals at higher percentiles (60th–80th vs. the 50th) was associated with faster DunedinPACE, whereas GrimAge2 EAA showed little evidence of mixture or individual-metal associations. For Hannum EAA, lower essential-metal mixture percentiles (10th–30th vs. the 50th) were associated with higher EAA, and the 70th percentile was associated with lower EAA. Zn had the highest within-group PIP in the essential group and was inversely associated with Hannum EAA in both BKMR and supplementary OLS analyses. The nonessential-metal mixture showed no clear overall association, and no clear pairwise metal–metal interactions were evident. These findings support measure-specific associations between early-pregnancy metal co-exposures and late-pregnancy DNAm-based aging but do not establish causality or a benefit of higher Zn exposure. Replication in larger pregnancy cohorts with repeated exposure and DNAm assessments is needed to evaluate the robustness and biological significance of these associations.

## Funding

This work was supported by the National Institutes of Health (NIH) under award numbers P50MD015705, P50ES026086, and UH3OD023287, and a U.S. Environmental Protection Agency (EPA) grant 83615801–0. Dr. Luis E. Maldonado was awarded the USC Maternal and Developmental Risks from Environmental and Social Stressors (MADRES) Center for Environmental Health Disparities’ Pilot Projects Program (2024). This work was additionally supported by grants U2CES026555 and U2CES026553 from the NIEHS as part of CHEAR. Some of the data used for this study were generated through grants supported by the NIEHS as part of CHEAR and are publicly available (DOI: 10.36043/1945_177, 10.36043/1945_159). The content of this paper is solely the responsibility of the authors and does not necessarily represent the official views of these funding organizations. The funders had no role in study design; data collection, analysis, or interpretation; writing of the report; or the decision to submit the article for publication.

## CRediT author contribution statement

Luis E. Maldonado: Conceptualization, Data Curation, Formal Analysis, Investigation, Methodology, Software, Writing - Original Draft, Writing - Review & Editing, Visualization, Funding Acquisition.

Sahra Mohazzab-Hosseinian: Resources, Writing - Review & Editing. Max T. Aung: Writing - Review & Editing.

Sandrah P. Eckel: Resources, Writing - Review & Editing. Shohreh F. Farzan: Supervision, Writing - Review & Editing. Theresa M. Bastain: Supervision, Writing - Review & Editing. Caitlin G. Howe: Resources, Writing - Review & Editing.

John D. Meeker: Resources, Writing - Review & Editing. Tingyu Yang: Data curation, Writing - Review & Editing. Jill E. Johnston: Writing - Review & Editing.

Rima Habre: Writing - Review & Editing. Helen B. Foley: Writing - Review & Editing.

Carrie V. Breton: Supervision, Writing - Review & Editing, Funding Acquisition.

## Declaration of competing interests

The authors declare that they have no known competing financial interests or personal relationships that could have appeared to influence the work reported in this paper.

## Data and code availability

The data underlying this article are not publicly available to protect participant privacy but may be made available by the corresponding author upon reasonable request. DNAm data for MADRES, however, are available in the database of Genotypes and Phenotypes (Accession Number: phs003194.v1.p1). The MADRES DNAm records in dbGaP are available through authorized access.

## Data Availability

The data underlying this article are not publicly available to protect participant privacy but may be made available by the corresponding author upon reasonable request. DNAm data for MADRES are available through authorized access in dbGaP (accession phs003194.v1.p1).

## Acknowledgments

We would like to thank the MADRES participants, the study staff, and our community clinic partners for their many contributions to this work. We would also like to thank Moira Bixby (Department of Environmental Medicine and Public Health, Icahn School of Medicine at Mount Sinai) from the CHEAR Data Center.

## Notes

### Competing Interest Statement

The authors have declared no competing interest.

### Author Declarations

The University of Southern California Institutional Review Board approved the study (HS-15-00498; approval date: October 19, 2015).

