## Supplemental Data 1 for "Early-Pregnancy Metal Mixtures and Maternal DNA Methylation-Based Aging in Late Pregnancy"

### SUPPLEMENTARY MATERIAL

**Supplementary Table S1.** Distributions of maternal DNA methylation-based age measures by pregnancy timepoint in MADRES (n = 131).

| Summary statistic | DunedinPACE[a] | | GrimAge2 EAA[b] | | Hannum EAA[b] | |
| --- | --- | --- | --- | --- | --- | --- |
| | Early Pregnancy | Late Pregnancy | Early Pregnancy | Late Pregnancy | Early Pregnancy | Late Pregnancy |
| Mean (SD) | 1.11 (0.1) | 1.17 (0.1) | -1.22 (2.9) | 0.88 (2.8) | -0.01 (3.2) | -0.16 (3.1) |
| Minimum | 0.86 | 0.96 | -9.59 | -6.66 | -9.26 | -8.36 |
| $5^{th}$ percentile | 0.95 | 1.01 | -5.69 | -3.57 | -6.15 | -5.39 |
| $10^{th}$ percentile | 0.98 | 1.03 | -5.01 | -2.3 | -4.08 | -3.88 |
| $25^{th}$ percentile | 1.03 | 1.1 | -3.26 | -0.86 | -1.79 | -2.38 |
| $50^{th}$ percentile | 1.1 | 1.16 | -1.21 | 0.92 | 0.25 | -0.11 |
| $75^{th}$ percentile | 1.18 | 1.24 | 0.49 | 2.63 | 2.09 | 2.07 |
| $90^{th}$ percentile | 1.24 | 1.29 | 2.41 | 4.22 | 4.14 | 3.81 |
| $95^{th}$ percentile | 1.27 | 1.31 | 3.66 | 4.99 | 5.04 | 4.77 |
| Maximum | 1.38 | 1.47 | 7.35 | 9.66 | 6.36 | 6.4 |

Abbreviations: MADRES, Maternal and Developmental Risks from Environmental and Social Stressors.

[a] DunedinPACE is a third-generation DNA methylation (DNAm)-based age measure developed to estimate the pace of multisystem physiological decline, expressed as years of biological aging per chronological year (Belsky et al., 2022).

[b] GrimAge2 is a second-generation epigenetic age estimator that incorporates DNAm surrogates for smoking and mortality-associated plasma proteins, as well as components related to C-reactive protein and hemoglobin A1c (Lu et al., 2022); and Hannum is a first-generation DNAm age estimator trained to predict chronological age (Hannum et al., 2013). For GrimAge2 and Hannum, epigenetic age acceleration (EAA) was defined as the residual from regressing DNAm age on chronological age, with positive and negative values indicating older and younger epigenetic age than expected, respectively.

**Supplementary Table S2.** Covariate-adjusted associations of maternal urinary arsenic (As) species in early pregnancy with maternal blood DNA methylation–estimated aging measures in late pregnancy in MADRES (n = 126).

| Arsenic (As) species | DunedinPACE[a] | GrimAge2 EAA[b] | Hannum EAA[b] |
| --- | --- | --- | --- |
| Arsenate (AsV) | 0.17 (0.04, 0.31) | 0.09 (-0.12, 0.30) | 0.05 (-0.11, 0.21) |
| Arsenite (AsIII) | 0.02 (-0.14, 0.19) | -0.02 (-0.2, 0.15) | 0.06 (-0.05, 0.18) |
| Monomethylarsonic acid (MMA) | 0.00 (-0.14, 0.15) | -0.09 (-0.26, 0.08) | 0.02 (-0.14, 0.19) |
| Dimethylarsinic acid (DMA) | -0.02 (-0.16, 0.12) | -0.14 (-0.28, 0.00) | 0.04 (-0.13, 0.2) |
| Arsenobetaine (AsB) | 0.02 (-0.13, 0.17) | -0.06 (-0.27, 0.14) | 0.12 (-0.05, 0.28) |
| Inorganic As (iAs; AsV + AsIII)[d] | 0.17 (0.03, 0.30) | 0.08 (-0.12, 0.27) | 0.07 (-0.07, 0.21) |
| AsIII + AsV + MMA + DMA | 0.04 (-0.11, 0.19) | -0.10 (-0.25, 0.06) | 0.04 (-0.12, 0.20) |
| Total Arsenic (As)[c] | 0.00 (-0.15, 0.14) | -0.08 (-0.23, 0.08) | 0.06 (-0.10, 0.22) |

Values are β coefficients (95% confidence intervals) from separate covariate-adjusted ordinary least squares regression models and represent the mean difference, in standard-deviation units of the corresponding aging biomarker, per 1-standard-deviation increase in the specific-gravity-adjusted, natural log-transformed arsenic measure. Models were adjusted for maternal chronological age and gestational age at late-pregnancy biospecimen collection, estimated cell type proportions (CD8T, CD4T, NK, B cells, and monocytes), ethnicity/nativity, household income, and pre-pregnancy body mass index. Abbreviations: MADRES, Maternal and Developmental Risks from Environmental and Social Stressors.

[a] DunedinPACE estimates the pace of biological aging and is interpreted as the number of years of biological aging occurring per chronological year; values greater than 1 indicate a faster pace of aging, whereas values less than 1 indicate a slower pace of aging.

[b] For GrimAge2 and Hannum, epigenetic age acceleration (EAA) was calculated as the residual from regressing DNAm-estimated epigenetic age on chronological age. EAA values are expressed in years, with positive and negative values indicating an epigenetic age that is older or younger than expected for the participant’s chronological age, respectively.

[c] Total As is the sum of all measured arsenic species, including arsenobetaine (AsB).

[d] Inorganic As (iAs) is the sum of arsenite [As(III)] and arsenate [As(V)].

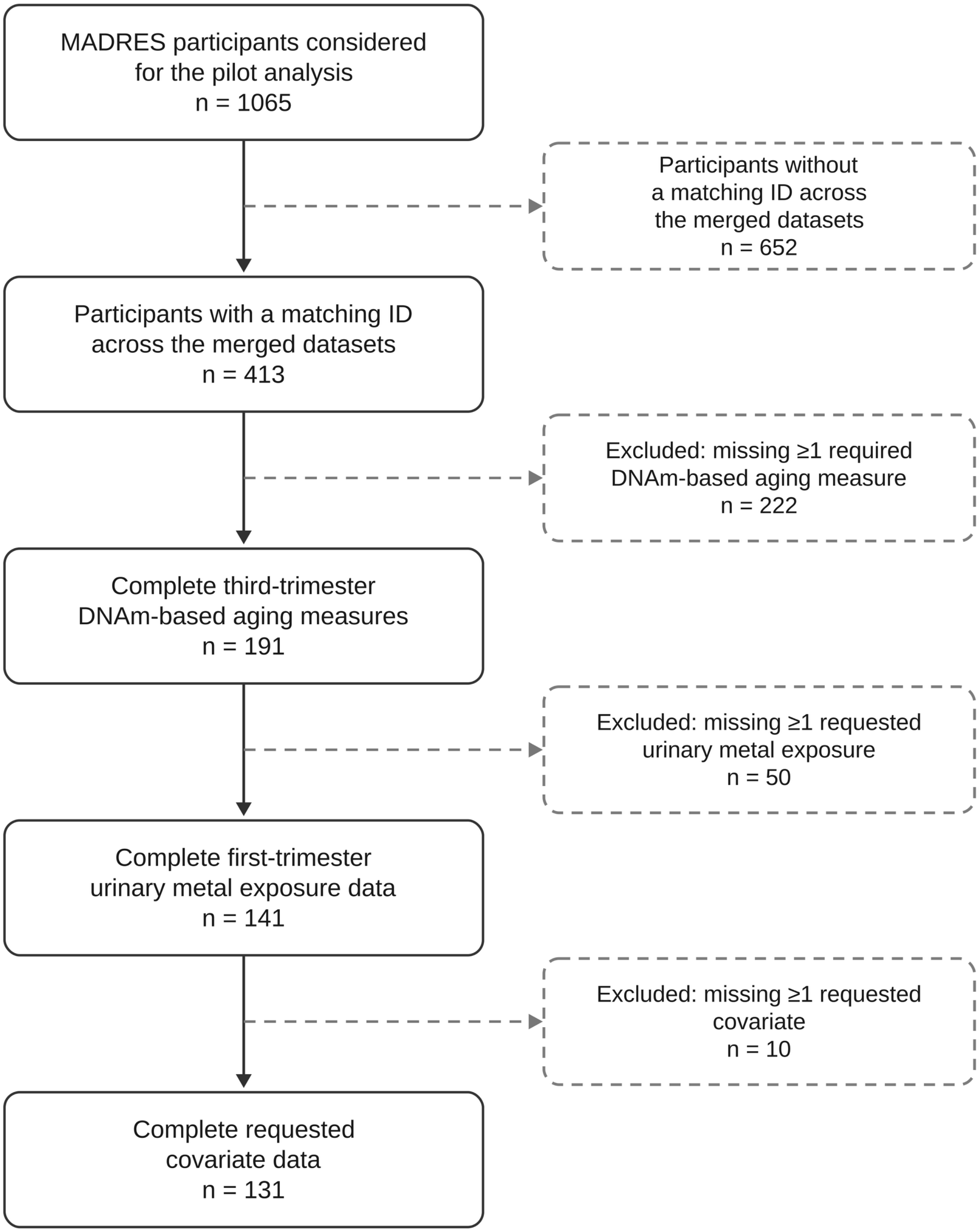


**Supplementary Figure S1.** Flowchart of study participants in the Maternal and Developmental Risks from Environmental and Social Stressors (MADRES) cohort study.

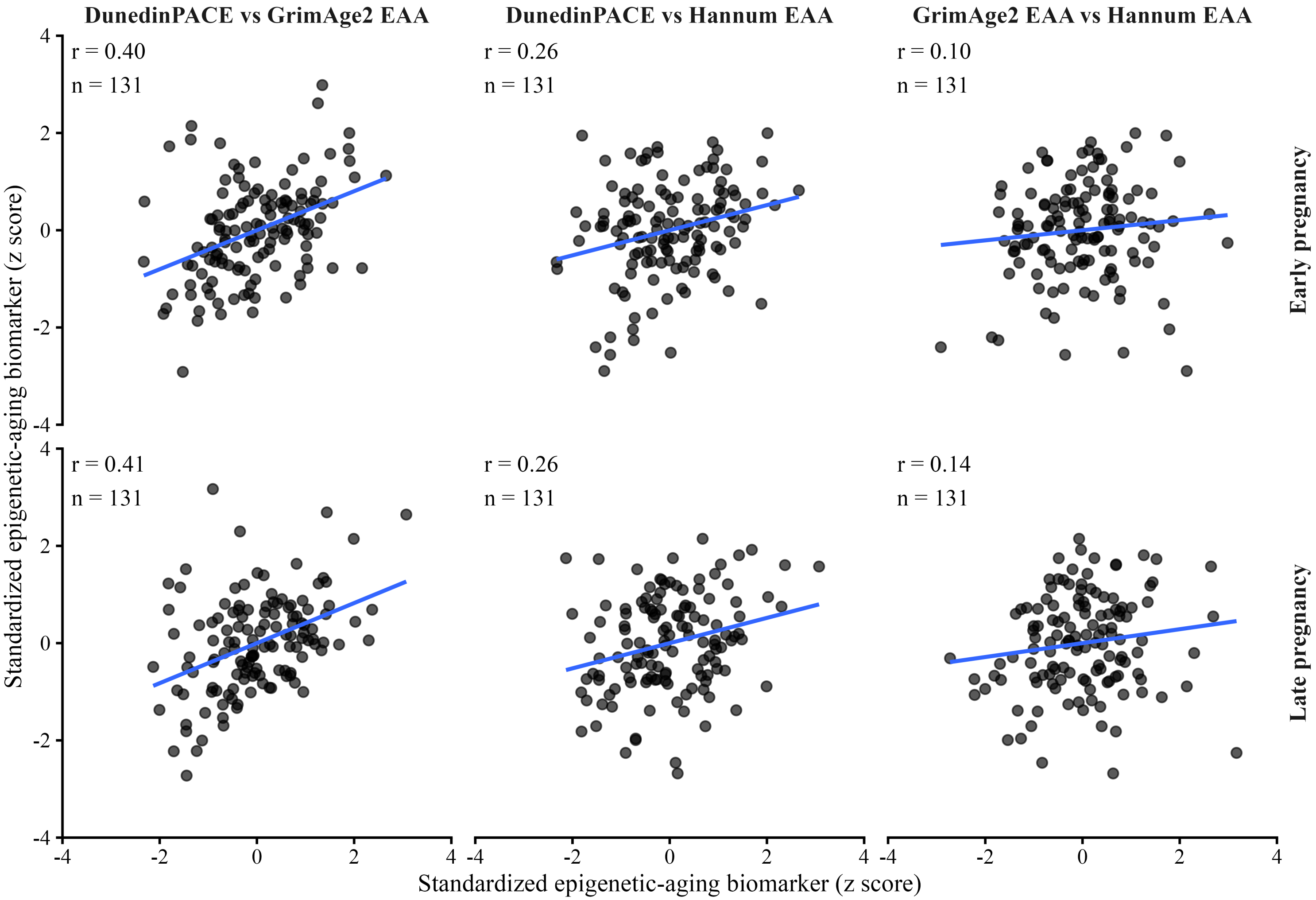



**Supplementary Figure S2. Pairwise correlations among standardized maternal DNA-methylated estimated measures of aging during early and late pregnancy in MADRES (n = 131).** Scatterplots show pairwise associations between DunedinPACE, GrimAge2 epigenetic age acceleration (EAA), and Hannum EAA separately during early and late pregnancy. Solid lines represent ordinary least-squares regression lines. Values reported within each panel are Pearson correlation coefficients (r). Biomarkers were standardized as timepoint-specific z scores within the analytic sample. Correlations of DunedinPACE with GrimAge2 EAA and Hannum EAA were statistically significant at both pregnancy timepoints (all $p<0.01$).

(A) Beta coefficient traces

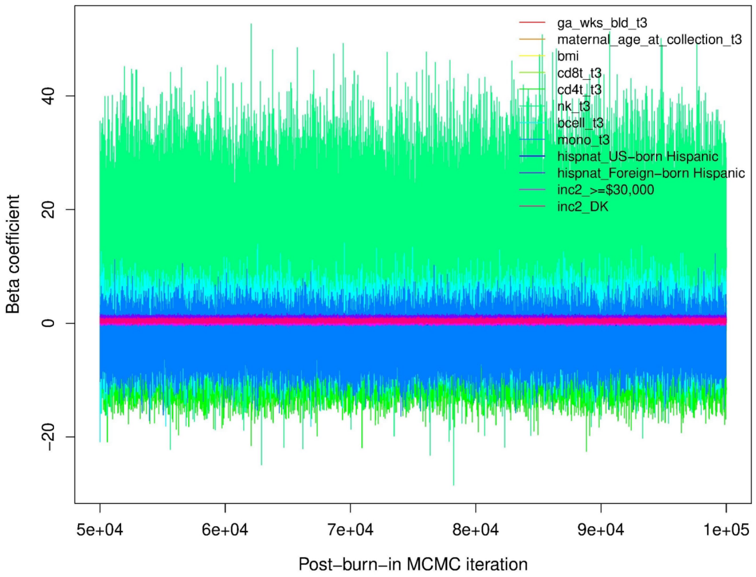


(B) Residual variance trace

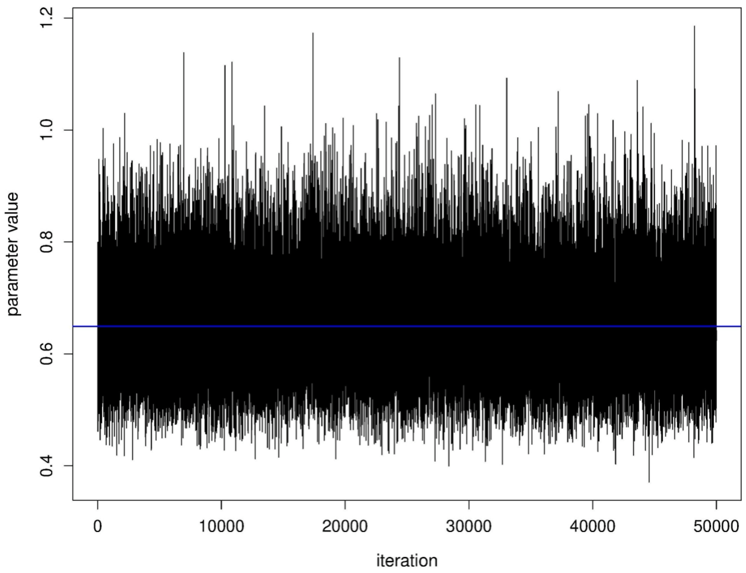


(C) Metal-specific relevance traces

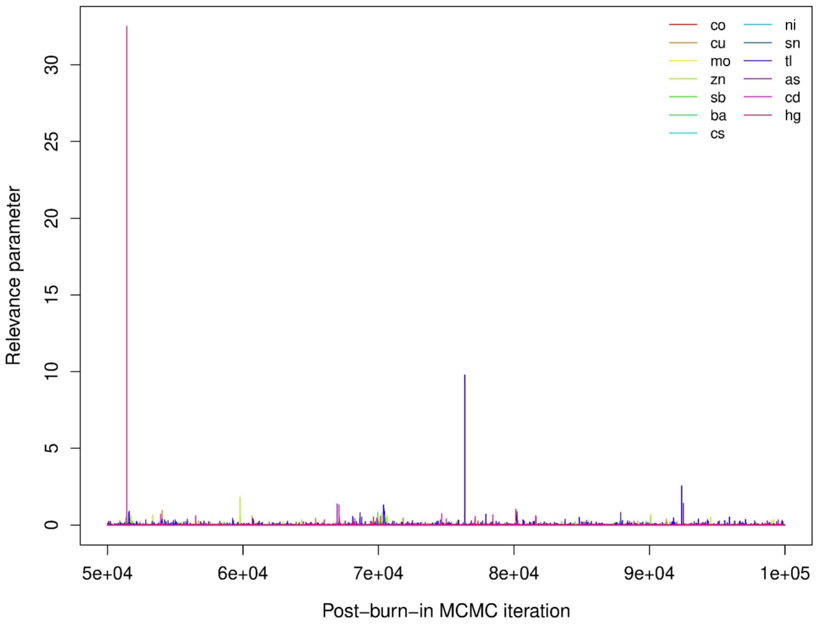

**Supplementary Figure S3. Bayesian kernel machine regression (BKMR) diagnostic trace plots for the hierarchical all-metal mixture model for DunedinPACE (n = 131).** Plots depict the posterior sampling trajectories across 50,000 post-burn-in Markov chain Monte Carlo (MCMC) iterations for (A) regression coefficients ($\beta$) for individual covariates in the adjustment set; (B) the residual variance ($\sigma^2$) of the overall model; and (C) metal-specific kernel relevance parameters ($r$), which govern the contribution of individual metals to the kernel exposure–response function. The adjustment set included maternal chronological age and gestational age at late-pregnancy biospecimen collection, estimated immune cell type proportions (CD8+ T cells, CD4+ T cells, natural killer cells, B cells, and monocytes), ethnicity/nativity, household income, and pre-pregnancy body mass index. Trace plots were visually inspected to assess chain mixing, stationarity, and potential convergence issues. Regression coefficients and residual variance exhibited relatively stable fluctuations around their respective posterior means, with no apparent systematic trends or sustained drift. Metal-specific relevance parameters remained predominantly near zero, with occasional transient spikes and no apparent sustained drift. Overall, the trace plots provide visual evidence consistent with approximate stationarity of the sampled parameters.

(A) Beta coefficient traces

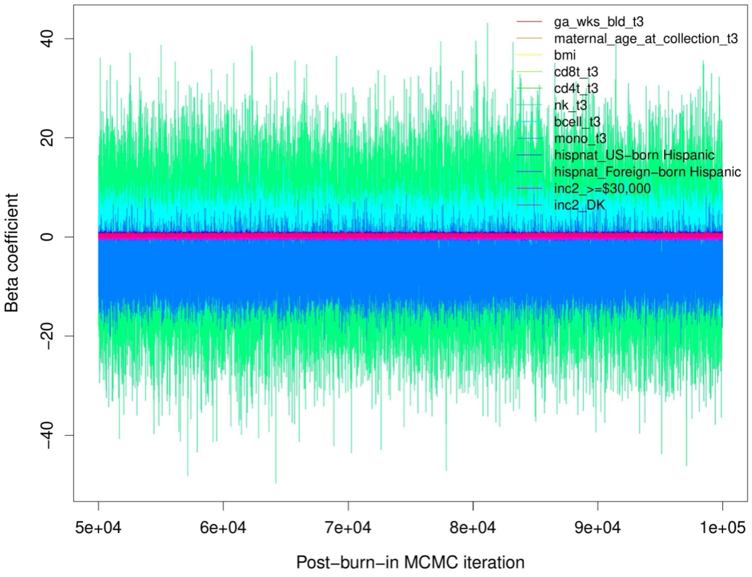



(B) Residual variance trace

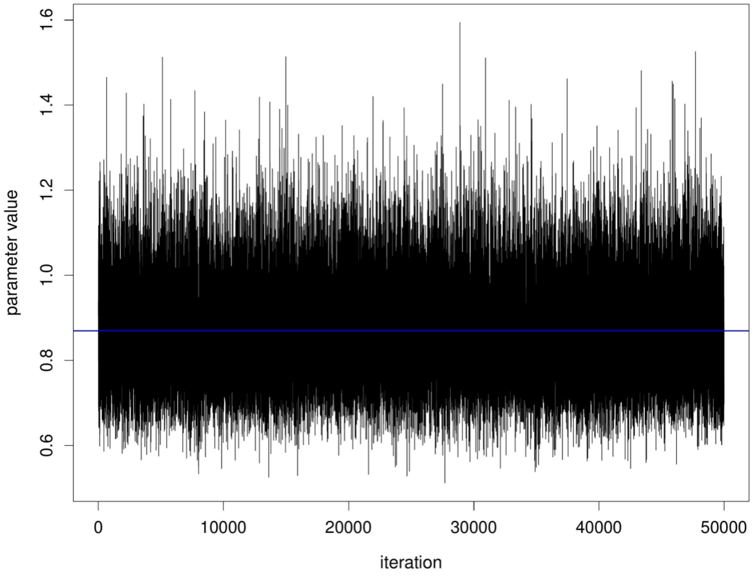



(C) Metal-specific relevance traces

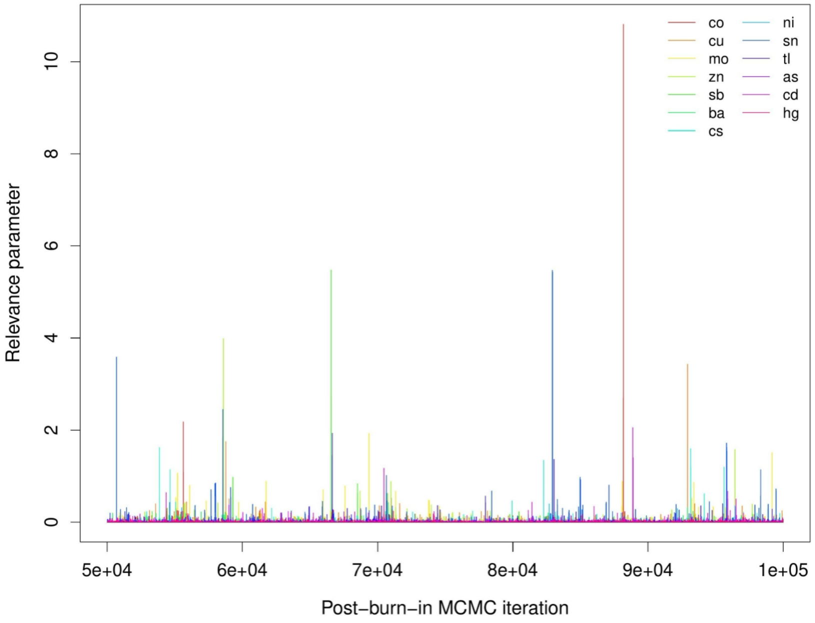

**Supplementary Figure S4. Bayesian kernel machine regression (BKMR) diagnostic trace plots for the hierarchical all-metal mixture model for GrimAge2 epigenetic age acceleration (n = 131).** Plots depict the posterior sampling trajectories across 50,000 post-burn-in Markov chain Monte Carlo (MCMC) iterations for (A) regression coefficients ($\beta$) for individual covariates in the adjustment set; (B) the residual variance ($\sigma^2$) of the overall model; and (C) metal-specific kernel relevance parameters ($r$), which govern the contribution of individual metals to the kernel exposure–response function. The adjustment set included maternal chronological age and gestational age at late-pregnancy biospecimen collection, estimated immune cell type proportions (CD8+ T cells, CD4+ T cells, natural killer cells, B cells, and monocytes), ethnicity/nativity, household income, and pre-pregnancy body mass index. Trace plots were visually inspected to assess chain mixing, stationarity, and potential convergence issues. Regression coefficients and residual variance exhibited relatively stable fluctuations around their respective posterior means, with no apparent systematic trends or sustained drift. Metal-specific relevance parameters remained predominantly near zero, with intermittent transient spikes of varying magnitude throughout the sampling period and no apparent sustained drift. Overall, the trace plots provide visual evidence consistent with approximate stationarity of the sampled parameters.

(A) Beta coefficient traces

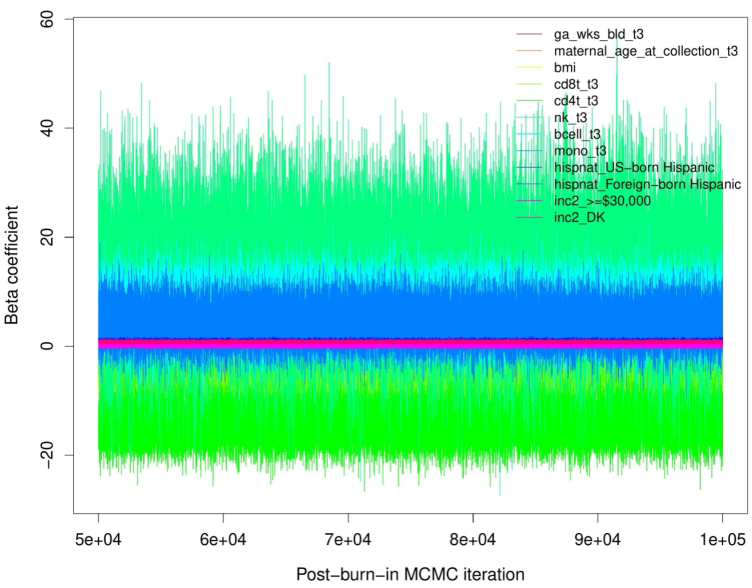


(B) Residual variance trace

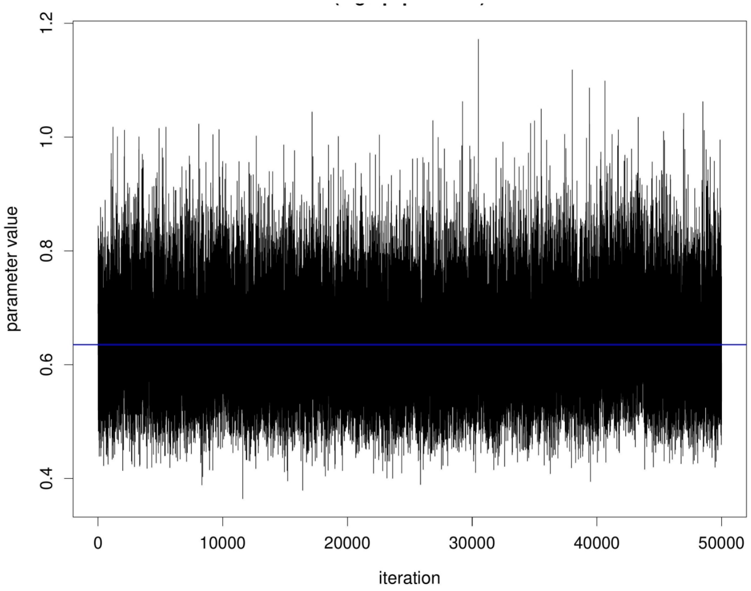


(C) Metal-specific relevance traces

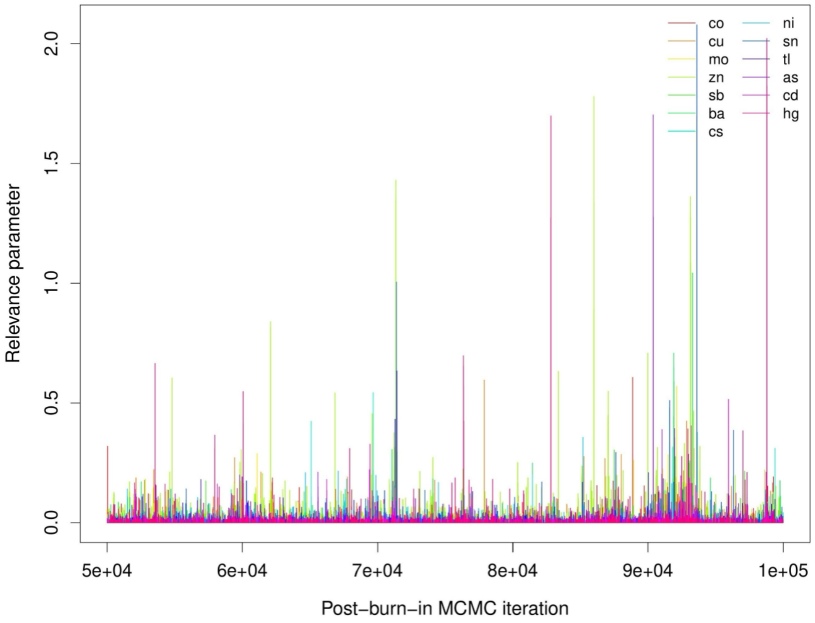

**Supplementary Figure S5. Bayesian kernel machine regression (BKMR) diagnostic trace plots for the hierarchical all-metal mixture model for Hannum epigenetic age acceleration (n = 131).** Plots depict the posterior sampling trajectories across 50,000 post-burn-in Markov chain Monte Carlo (MCMC) iterations for (A) regression coefficients ($\beta$) for individual covariates in the adjustment set; (B) the residual variance ($\sigma^2$) of the overall model; and (C) metal-specific kernel relevance parameters ($r$), which govern the contribution of individual metals to the kernel exposure–response function. The adjustment set included maternal chronological age and gestational age at late-pregnancy biospecimen collection, estimated immune cell type proportions (CD8+ T cells, CD4+ T cells, natural killer cells, B cells, and monocytes), ethnicity/nativity, household income, and pre-pregnancy body mass index. Trace plots were visually inspected to assess chain mixing, stationarity, and potential convergence issues. Regression coefficients and residual variance exhibited relatively stable fluctuations around their respective posterior means, with no apparent systematic trends or sustained drift. Metal-specific relevance parameters remained predominantly near zero, with intermittent transient spikes of varying magnitude that appeared more concentrated during the latter portion of the sampling period. Overall, the trace plots provide visual evidence consistent with approximate stationarity of the regression coefficients and residual variance.

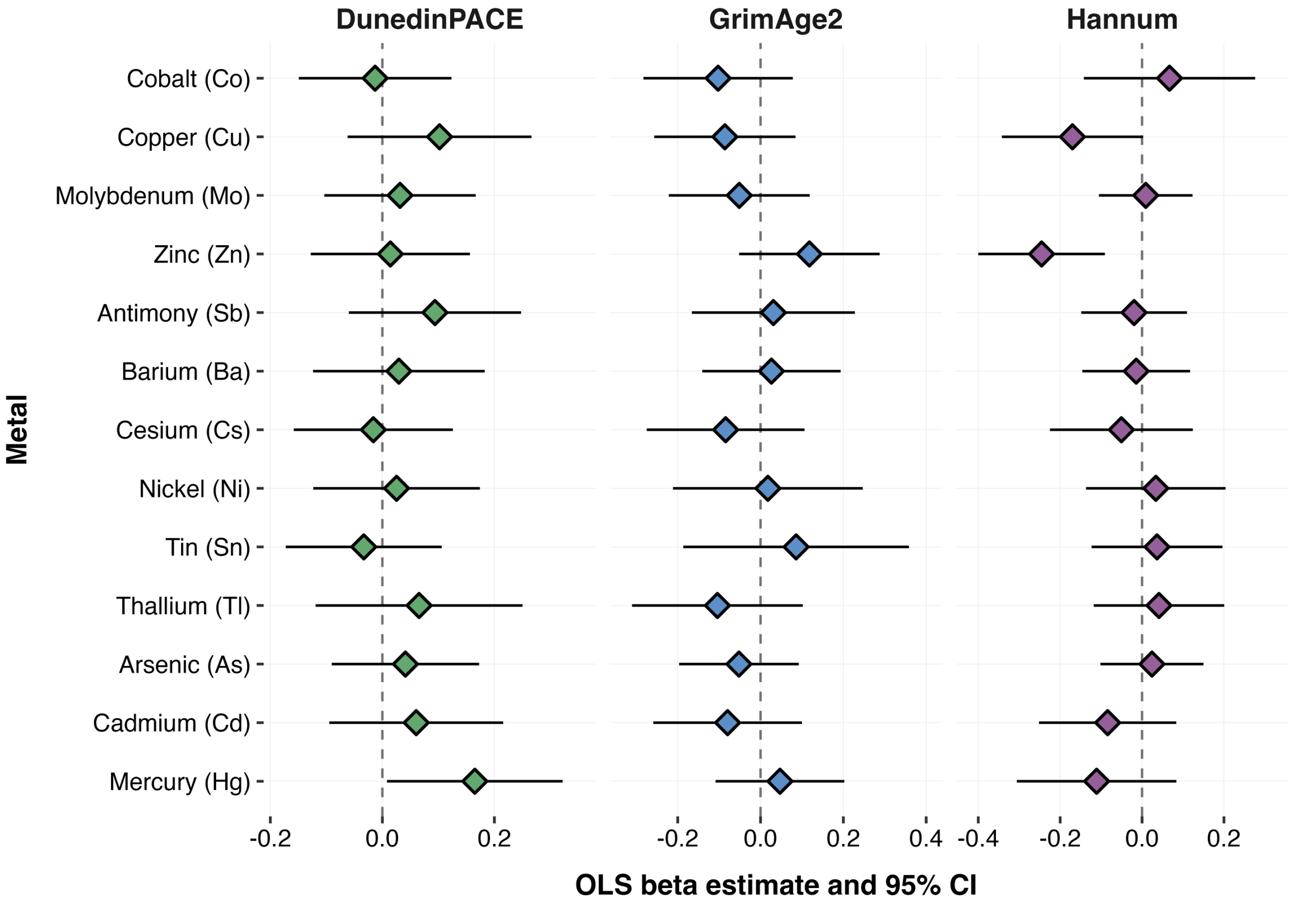


**Supplementary Figure S6. Associations from covariate-adjusted ordinary least squares (OLS) regression models between individual maternal urinary metal concentrations and blood DNA methylation–estimated biomarkers of aging in late pregnancy among MADRES participants (n = 131).** Point estimates (diamonds) and horizontal lines represent estimated mean differences and 95% confidence intervals, respectively, in maternal DunedinPACE (green), GrimAge2 (blue) epigenetic age acceleration, and Hannum (purple) epigenetic age acceleration. The dashed vertical line indicates the null value of zero. Metal concentrations were adjusted for urinary specific gravity, natural log-transformed to improve normality, and standardized. Estimates represent the mean difference, in standard-deviation units of the corresponding aging biomarker, per 1-standard-deviation increase in the specific-gravity-adjusted, natural log-transformed metal concentration. Each metal was evaluated in a separate model adjusted for maternal chronological age and gestational age at late-pregnancy biospecimen collection, estimated cell type proportions (CD8T, CD4T, NK, B cells, and monocytes), ethnicity/nativity, household income, and pre-pregnancy body mass index.

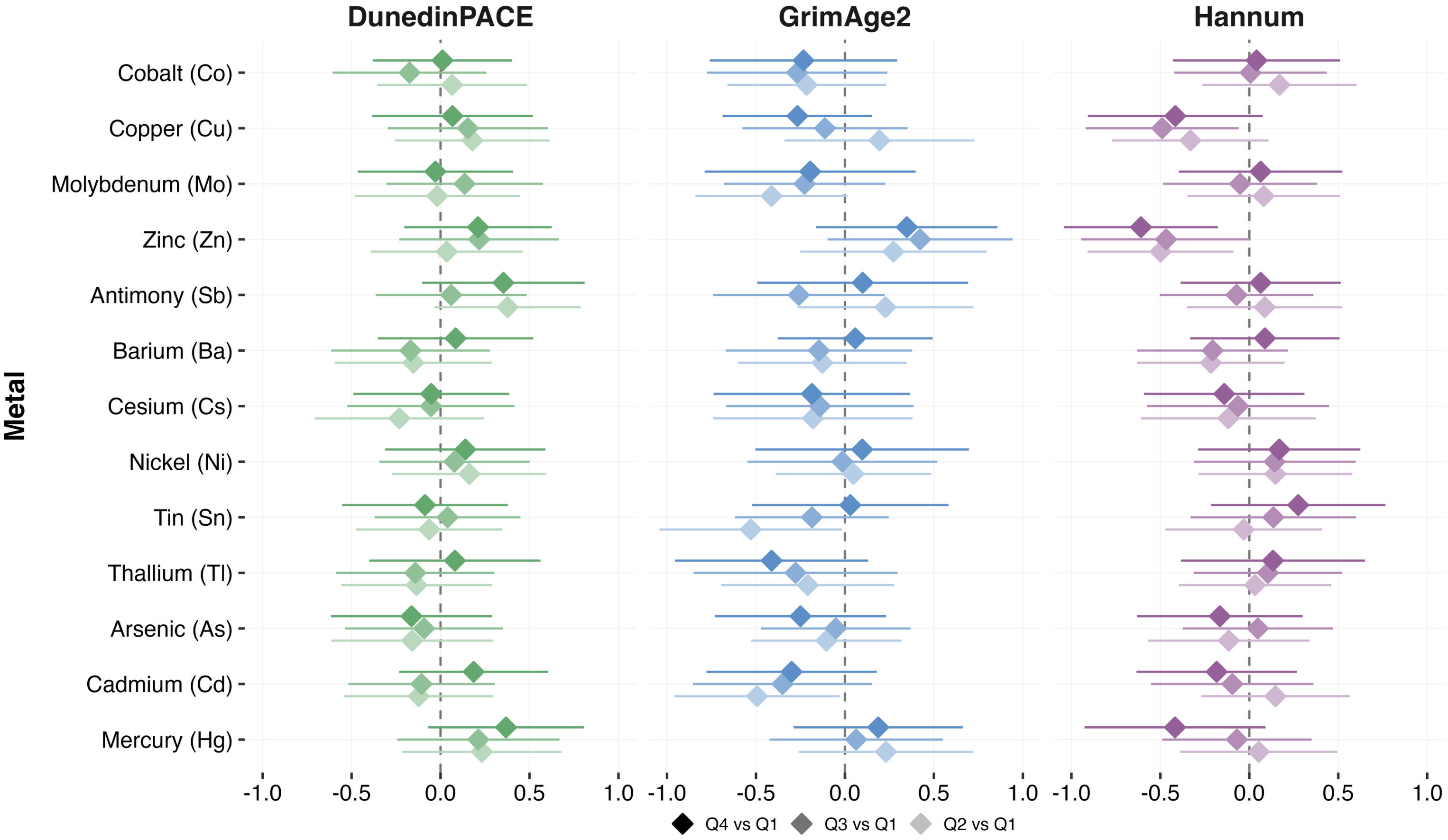


**Supplementary Figure S7. Associations between individual maternal urinary metal concentration levels (quartiles) and blood DNA methylation–estimated biomarkers of aging in late pregnancy among MADRES participants (n = 131).** Point estimates (diamonds) and horizontal lines represent estimated mean differences and 95% confidence intervals, respectively, in maternal DunedinPACE (green), GrimAge2 (blue) epigenetic age acceleration, and Hannum (purple) epigenetic age acceleration. The dashed vertical line indicates the null value of zero. Metal concentrations were adjusted for urinary specific gravity, natural log-transformed to improve normality, standardized, and categorized into quartiles (Q). Estimates compare higher quartiles (Q2, light color shade; Q3, medium color shade; and Q4, dark color shade) with the lowest quartile (Q1; reference). Aging biomarkers were also standardized; therefore, estimates are expressed in standard-deviation units of the corresponding biomarker. Each metal was evaluated in a separate model adjusted for maternal chronological age and gestational age at late-pregnancy biospecimen collection, estimated cell type proportions (CD8T, CD4T, NK, B cells, and monocytes), ethnicity/nativity, household income, and pre-pregnancy body mass index.

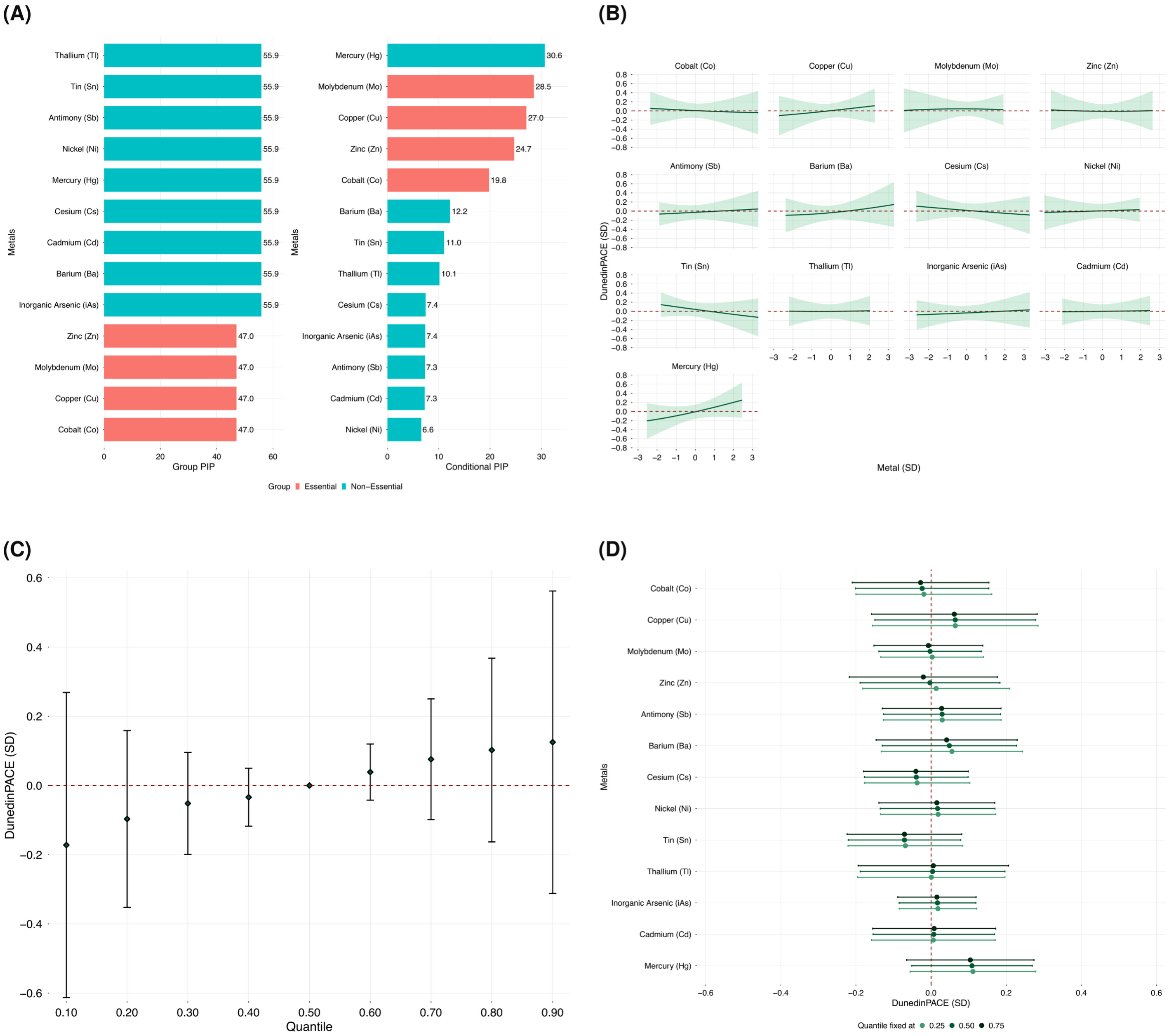

(A)
Metals
Thallium (Tl) 55.9
Tin (Sn) 55.9
Antimony (Sb) 55.9
Nickel (Ni) 55.9
Mercury (Hg) 55.9
Cesium (Cs) 55.9
Cadmium (Cd) 55.9
Barium (Ba) 55.9
Inorganic Arsenic (iAs) 55.9
Zinc (Zn) 47.0
Molybdenum (Mo) 47.0
Copper (Cu) 47.0
Cobalt (Co) 47.0
0 20 40 60
Group PIP
Metals
Mercury (Hg) 30.6
Molybdenum (Mo) 28.5
Copper (Cu) 27.0
Zinc (Zn) 24.7
Cobalt (Co) 19.8
Barium (Ba) 12.2
Tin (Sn) 11.0
Thallium (Tl) 10.1
Cesium (Cs) 7.4
Inorganic Arsenic (iAs) 7.4
Antimony (Sb) 7.3
Cadmium (Cd) 7.3
Nickel (Ni) 6.6
0 10 20 30
Conditional PIP
Group Essential Non−Essential
(B)
DunedinPACE (SD)
Cobalt (Co)
Copper (Cu)
Molybdenum (Mo)
Zinc (Zn)
0.8 0.6 0.4 0.2 0.0 −0.2 −0.4 −0.6 −0.8
Antimony (Sb)
Barium (Ba)
Cesium (Cs)
Nickel (Ni)
0.8 0.6 0.4 0.2 0.0 −0.2 −0.4 −0.6 −0.8
Tin (Sn)
Thallium (Tl)
Inorganic Arsenic (iAs)
Cadmium (Cd)
0.8 0.6 0.4 0.2 0.0 −0.2 −0.4 −0.6 −0.8
−3 −2 −1 0 1 2 3
−3 −2 −1 0 1 2 3
−3 −2 −1 0 1 2 3
Mercury (Hg)
0.8 0.6 0.4 0.2 0.0 −0.2 −0.4 −0.6 −0.8
−3 −2 −1 0 1 2 3
Metal (SD)
(C)
DunedinPACE (SD)
0.6 0.4 0.2 0.0 −0.2 −0.4 −0.6
0.10 0.20 0.30 0.40 0.50 0.60 0.70 0.80 0.90
Quantile
(D)
Metals
Cobalt (Co)
Copper (Cu)
Molybdenum (Mo)
Zinc (Zn)
Antimony (Sb)
Barium (Ba)
Cesium (Cs)
Nickel (Ni)
Tin (Sn)
Thallium (Tl)
Inorganic Arsenic (iAs)
Cadmium (Cd)
Mercury (Hg)
−0.6 −0.4 −0.2 0.0 0.2 0.4 0.6
DunedinPACE (SD)
Quantile fixed at 0.25 0.50 0.75

**Supplementary Figure S8. Sensitivity analysis of urinary metal mixtures and maternal DunedinPACE using Bayesian kernel machine regression (BKMR), substituting inorganic arsenic for total arsenic ($n = 126$).** (A) Group and conditional posterior inclusion probabilities (PIPs), representing the posterior probability of inclusion of each metal group (essential and nonessential) and of each individual metal conditional on inclusion of its respective group. PIPs are expressed as percentages. (B) Univariate exposure–response functions depicting associations between individual metals and DunedinPACE, with all other mixture components held at their respective medians. (C) Overall mixture association, estimated as the difference in DunedinPACE when all metals were simultaneously set at their respective percentiles (10th–90th), relative to their respective 50th percentiles. (D) Individual-metal associations, estimated as the difference in DunedinPACE when each metal was increased from its 25th to 75th percentile, with all other mixture components held at their respective 25th, 50th, or 75th percentiles. Solid curves and points represent posterior mean estimates, shaded regions and error bars represent 95% posterior credible intervals (CrIs), and dashed reference lines indicate the null. Metal exposures and DunedinPACE were standardized and expressed in standard deviation (SD) units. The adjustment set included maternal chronological age and gestational age at late-pregnancy biospecimen collection, estimated immune cell type proportions (CD8+ T cells, CD4+ T cells, natural killer cells, B cells, and monocytes), ethnicity/nativity, household income, and pre-pregnancy body mass index.
